# Ovulation confirmation and menstruation forecasting from smart ring temperature: a validation study

**DOI:** 10.64898/2026.12.14.26370411

**Authors:** Nihav Dhawale, Surya Shekhawat, Aditi Shanmugam, Arnesh Gade, Kate Davies, Al Pirrie, Robert Milnes, Vinayak Narasimhan

**Affiliations:** Ultrahuman, Bengaluru, India; viO HealthTech Limited, Camberley, United Kingdom

**Keywords:** ovulation detection, menstrual cycle, wearable electronic devices, body temperature, luteinizing hormone, polyendocrine metabolic ovarian syndrome, polycystic ovary syndrome, fertility awareness, menstruation, digital health

## Abstract

**Background:** Temperature algorithms can confirm ovulation a few days after it occurs. The OvuSense algorithm, from a fertility monitor regulated as a medical device, now runs on finger temperature from the Ultrahuman Ring. We measured how often and how soon it confirms ovulation and how closely its ovulation day agrees with urinary luteinizing hormone (LH) tests. We also tested whether that day improves the forecast of the next menstruation.

**Methods:** We ran the algorithm on ring temperature in 2368 cycles from 1482 users, each with a positive LH test. The reference was the LH-based ovulation day, the day after the last positive test. We reran the algorithm on 50,819 cycles of randomly sampled users with the temperature rise removed. A trained reader charted 193 LH-tested cycles blind. The combined forecast of menstruation was the mean of a calendar forecast and one from the OvuSense ovulation day and the user’s luteal length.

**Results:** The algorithm confirmed ovulation in 88.1% of these cycles (sensitivity; 95% confidence interval 86.8%-89.3%), a median of 4 mornings after the LH-based day. Its ovulation day fell within 2 days of the LH-based day in 77.8% of confirmed cycles (positive predictive value; 95% confidence interval 75.9%-79.6%), 70.5% in users reporting irregular cycles, and 72.8% in users reporting polyendocrine metabolic ovarian syndrome (PMOS). It confirmed ovulation in 4.3% of cycles with the rise removed. The OvuSense ovulation day fell within 2 days of the charted day in 73 of 93 confirmed cycles charted as ovulatory, and the LH-based day in 74. At confirmation, a median of 9 days before menstruation, the combined forecast fell within 2 days of its start in 71.1% of LH-tested cycles and the calendar forecast in 59.3% (difference 11.8 percentage points; 95% confidence interval 10.3-13.4).

**Conclusions:** A ring worn at night placed the ovulation day close to the LH-based day and confirmed ovulation in most cycles without any test, including in users with irregular cycles or PMOS. The ovulation day also improved the forecast of the next menstruation. A study against transvaginal ultrasound, the reference standard for ovulation, is the next step.

## Background

Knowing whether and when ovulation occurred helps couples who are trying to conceive, because intercourse leads to conception only in the 6 days that end on the day of ovulation [1]. It also matters when cycles are irregular, because ovulatory disorders are a common cause of infertility [2]. A surge of luteinizing hormone (LH), detected by a urine test, signals that ovulation is likely within a day or two [3]. A later rise in progesterone is evidence that ovulation followed [4]. Progesterone also raises core body temperature by 0.3 to 0.7 °C through the luteal phase [5]. A sustained temperature rise therefore confirms ovulation a few days later. Wearable devices record this rise at the wrist and the finger every night, without effort from the wearer [6, 7].

A confirmed ovulation day can also improve the forecast of the next menstruation. Menstrual tracking apps forecast it from the lengths of earlier cycles [8]. Yet cycle length varies mostly in the follicular phase, before ovulation, and the luteal phase is steadier [9–11]. A forecast that counts forward from a confirmed ovulation day should therefore be more accurate.

### Prior work

Several studies have validated wearable sensors of ovulation against urinary LH tests [6, 7, 12, 13]. Two large studies tested temperature alone. A ring algorithm, evaluated in 1155 cycles, was applied only after each cycle had ended and only to cycles that met rules on phase length [14]. Its ovulation days therefore came too late to help forecast the next menstruation. A wrist-worn algorithm, evaluated in 889 cycles, ran during the cycle and gave its estimate a median of 4 days after ovulation [15]. It also forecast the next menstruation from that estimate, in participants with at least 8 menstruations in the past year. The study did not report how far in advance each forecast was made.

The OvuSense algorithm, studied here, also confirms ovulation during the cycle. It is part of the OvuSense fertility monitor, a class IIa medical device in the European Union, the United Kingdom, and Australia and a class II device in Canada [16–19]. The monitor’s vaginal sensor version received US Food and Drug Administration 510(k) clearance in 2013 [20]. With its manufacturer’s skin-worn sensor, the algorithm agreed with a vaginal-sensor reference in 90% of cycles, on the ovulation day within 3 days or on the absence of ovulation [21]. The same algorithm now runs on finger temperature from the Ultrahuman Ring, and finger temperature may behave differently from temperature at the sites it was designed for. Ring users also include many people with irregular cycles or polyendocrine metabolic ovarian syndrome (PMOS), formerly polycystic ovary syndrome (PCOS) [22].

Neither large study of temperature alone tested an algorithm that runs during the cycle on finger temperature. An earlier company report validated the algorithm on ring temperature against home urine hormone tests [23]. To our knowledge, no study has reported how much an ovulation day confirmed during the cycle improves the forecast in users with irregular cycles or PMOS.

### Objectives

We validated the OvuSense algorithm on the Ultrahuman Ring from the temperature sensor to the forecast of menstruation. Our primary aim was to measure how closely the OvuSense ovulation day agreed with urinary LH tests, the reference of both large studies. Our second aim was to measure how often and how soon the algorithm confirmed ovulation. Our third aim was to test whether its ovulation day improved the forecast of the next menstruation over a calendar forecast.

We report agreement with the LH tests as sensitivity and positive predictive value (PPV). Sensitivity is the share of LH-tested cycles in which the algorithm confirmed ovulation, and it answers how often. The PPV is the share of OvuSense ovulation days that fell close to the day derived from the tests, and it answers how closely. Both need only cycles with a positive test. No cycle in our LH cohort was known to be anovulatory, so the cohort could not establish accuracy. Four further checks included negative cycles, in which no confirmation was expected.

## Methods

### Study design

This study validated the OvuSense ovulation day against urinary LH tests, in records that users had already logged (Figure 1). Additional file 1 holds the supplementary material, and its Table S1 defines the terms used. We followed the Standards for Reporting of Diagnostic Accuracy Studies (STARD) 2015 statement [24], and Additional file 2 is the completed STARD checklist.

**Figure 1:**
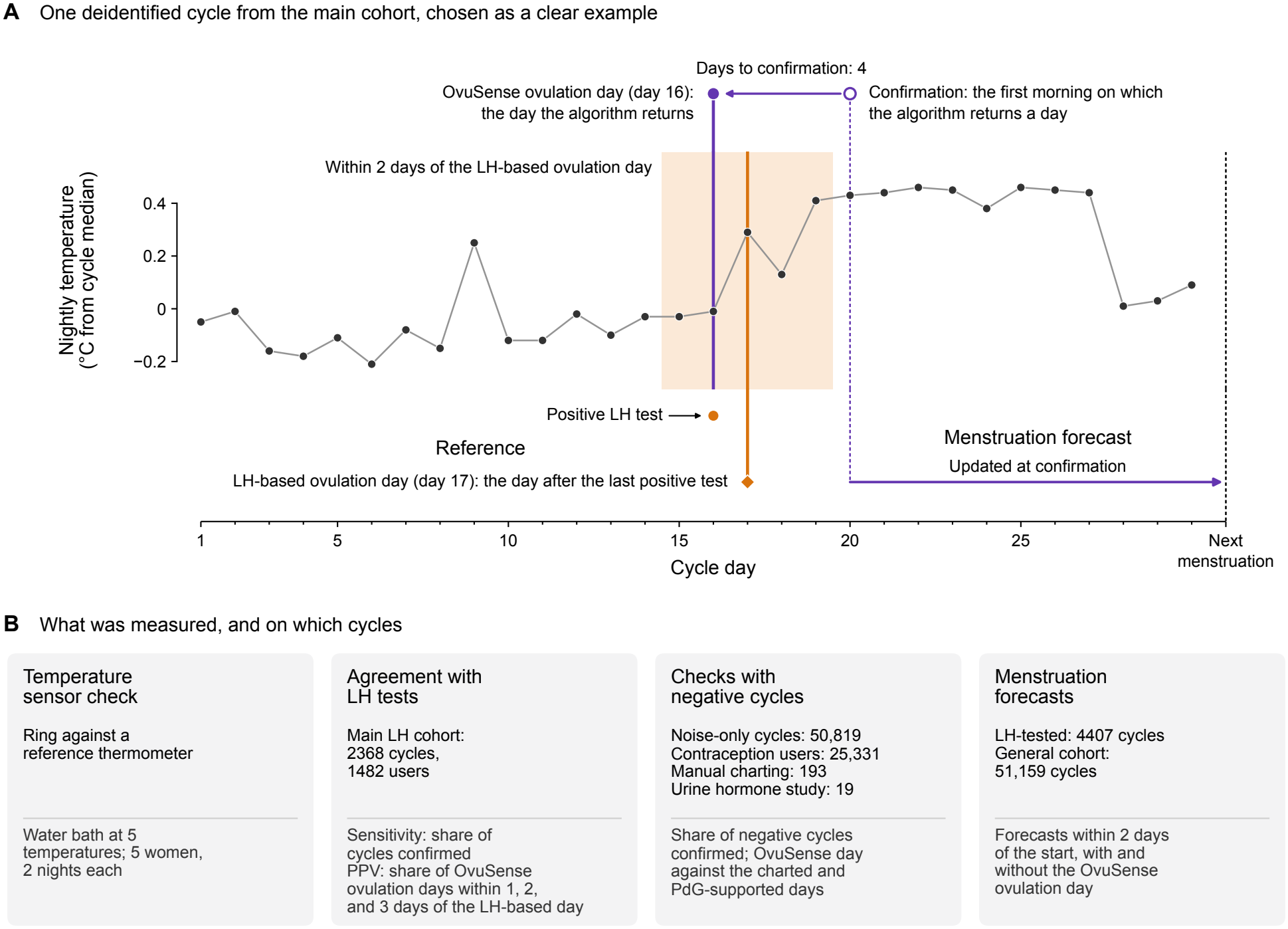
Study design. (A) One deidentified cycle from the main cohort, chosen as a clear example. Dots are nightly ring temperatures. The reference is the LH-based ovulation day, here day 17, the day after the last positive urinary LH test. The algorithm placed ovulation on day 16 and first returned that day on the morning of day 20, so days to confirmation was 4. The forecast of the next menstruation was updated that morning. OvuSense ovulation days in the shaded band count as within 2 days of the LH-based ovulation day. (B) The 4 sets of analyses, with the data each used and what each measured. No confirmation was expected in negative cycles. LH: luteinizing hormone; PdG: pregnanediol glucuronide; PPV: positive predictive value.

### Participants and data

We used records from users of the Ultrahuman Ring (Ultrahuman Healthcare, Bengaluru, India), a smart ring that measures finger skin temperature through the night. Users logged the start of each menstruation and the results of urinary LH tests in the companion application. In setup questions, they reported whether their cycles were regular, whether they had PMOS (asked under its former name, PCOS), their goal, and their contraception. We used each user’s latest answers.

A cycle was eligible if the user had logged it and it had closed after 15 to 90 days. We included users whose self-reported age confirmed that they were 18 years or older when the cycle began. We excluded users who reported hormonal contraception, hormone replacement therapy, ovulation induction, or in vitro fertilization, users not recorded as female, and staff accounts. We did not exclude irregular cycles or reported conditions (Figure S1).

A cycle had regular wear when it had a ring record on at least 90% of its nights. We drew the general cohort from a random 10% of the users who had at least 30 nights of ring data and a completed cycle that started between January 2025 and September 2026. It held all of their eligible cycles with regular wear. The LH cohort comprised every eligible cycle with a logged positive LH test that started between May 2025 and October 2026. The main LH cohort kept those with regular wear.

### Temperature sensor

The algorithm reads changes in a wearer’s nightly temperature, so the ring must track such changes. We compared the ring with a reference thermometer (iButton; Maxim Integrated) [25] in a water bath held at 5 temperatures from 32 to 41 °C. We also compared them on the body: 5 women wore 2 rings and a thermometer during sleep for 2 nights each (Supplementary Methods S1; Supplementary Results S1; Figure S2).

### Algorithm

Ovulation was confirmed by the OvuSense algorithm, which viO HealthTech (Camberley, UK) developed for its skin-worn temperature sensor, OvuFirst [21], and supplies to Ultrahuman through a cloud interface. Each night’s ring temperatures are combined into one nightly value. Every morning, the algorithm receives the nightly values of the cycle so far. It returns the cycle day on which it places ovulation, or no day if it has not detected ovulation. Because it reads the whole cycle again each morning, later nights can move or withdraw a day that it returned earlier. It is not given the date of the next menstruation.

We ran the algorithm in this way on the stored temperatures of every cycle, once for each morning. A cycle was confirmed when the algorithm still returned a day on the cycle’s last morning, and that day is the OvuSense ovulation day. Days to confirmation is the number of days from the ovulation day first returned to the morning on which the algorithm returned it (Figure 1A).

### Reference standard

The reference was the LH-based ovulation day, defined as the day after the last positive urinary LH test logged in the cycle, as in Thigpen et al. [14]. Users performed the tests themselves, and the test brand was not recorded.

### Checks that include negative cycles

Four checks included negative cycles: noise-only cycles, the cycles of users who reported ovulation-suppressing contraception, manual charting, and a urine hormone study.

Each noise-only cycle was rebuilt from a general-cohort cycle that had no logged positive LH test. It keeps the night-to-night variation in temperature but has no sustained rise, so a confirmation in it counts as false (Supplementary Methods S2).

The contraception check used the users excluded for reporting an ovulation-suppressing method: the combined pill, vaginal ring, implant, injection, or patch. We ran the algorithm on every completed cycle of these users, at any wear. Adherence was not recorded.

In manual charting, a trained reader marks ovulation on the temperature chart with the “three over six” rule: 3 consecutive temperatures above the preceding 6 [21, 26]. A fertility awareness method that pairs this rule with cervical mucus observation placed ovulation within 1 day of ultrasound and LH measurement in 89% of 62 cycles [27]. We compared the OvuSense and LH-based ovulation days with the charted ovulation day, because LH tests date the surge and cannot show the day of ovulation.

We charted LH-tested cycles in 2 sets of 100, with 1 cycle per user in each set. Seven cycles fell in both sets, leaving 193 distinct cycles. Each set was drawn to over-represent disagreement between the algorithm and the LH tests (Supplementary Methods S3; Table S2).

The charting was blinded. A trained reader saw 1 ring temperature per night by cycle day, the nightly value that the algorithm uses. The chart carried no user identifier, calendar date, LH result, or output of the algorithm.

The charting rules were written before this study from published fertility awareness rules, and they are not those of the algorithm (Supplementary Methods S3). The charted ovulation day was the last low night before the 3 raised temperatures, the third at least 0.3 °C above the highest of the preceding 6. A cycle with enough usable nights and no such rise was charted as not ovulatory. A cycle with too many missing nights, or with a rise that did not clearly meet the rules, could not be classified.

In the urine hormone study, a 2024 company study, volunteers wore the ring and tested their urine at home with a hormone monitor (Inito, Bengaluru, India) [28]. A rise in urinary pregnanediol glucuronide (PdG), a metabolite of progesterone, after the LH surge is evidence that ovulation followed it [4]. The earlier company report analyzed an overlapping set of cycles from the same study [23]. Ring temperature was available for 19 cycles from 10 participants. Three of the participants held company accounts. The exclusion of staff accounts applied to the user cohorts only.

We defined a PdG-supported ovulation day as the day after the highest LH value in the cycle, whatever that value. It counted only if PdG reached 5 µg/mL within the next 10 days. The threshold was adopted from Bouchard et al. [4], whose protocol asked for 3 consecutive positive tests (Supplementary Methods S4).

### Forecasts of the next menstruation

We built the forecast of the start of the next menstruation in documented steps (Supplementary Methods S5). The calendar forecast, which tracking apps commonly use [8], added the median length of the user’s last 6 cycles to the cycle start. The luteal-based forecast added the user’s usual luteal length, or 13 days when the user had none, to the ovulation day that the algorithm returned. At least one fertility app forecasts in this way [29], and the method rests on the luteal phase, the steadier part of the cycle [9, 10]. The combined forecast was the mean of these 2 forecasts, the simplest rule for combining forecasts whose errors differ [30, 31].

Last, we tested whether a learned forecast added accuracy. The model-combined forecast replaced the calendar forecast in that mean with a gradient-boosted model of cycle length. The model was fitted to the cycle histories of users who had logged no LH test, and no scored user contributed to its training. Every forecast that used the ovulation day was issued at confirmation and used the day returned that morning, whether or not the algorithm later moved or withdrew it.

### Outcomes

Sensitivity was the share of LH-tested cycles in which ovulation was confirmed. The PPV was the share of OvuSense ovulation days within 1, 2, and 3 days of the LH-based ovulation day. No cycle was known to be anovulatory, so the PPV counts only errors in timing. The PPV, with the mean absolute error (MAE), was the primary outcome, and sensitivity and days to confirmation were secondary. We also report the share within each tolerance over all cycles, with each unconfirmed cycle counted as outside it. For the forecasts, the outcome was the share within 2 days of the next logged start of menstruation. It was scored at confirmation, in LH-tested cycles and in the general cohort.

Additional analyses used cycles with any amount of wear and cycles with positive tests on 1 day or on 2 or more days. Another used cycles that met the phase-length rules of Thigpen et al. [14] (Supplementary Results S2). Results by reported regularity, reported PMOS, age, and cycle length are descriptive.

### Statistical analysis

We pooled each outcome over cycles and estimated 95% confidence intervals (CIs) with a bootstrap that resampled users (2000 replicates, percentile intervals). Comparisons between forecasts were paired on the same cycles. Counts from manual charting and the urine hormone study are reported without intervals, because those cycles were few or chosen by design. Analyses used Python (versions 3.12 and 3.14) and NumPy (versions 2.4 and 2.5).

We used a large language model, Claude (Anthropic), to assist with the analysis and figure code and with drafting and editing the text. The authors reviewed all code, results, and text, and they take full responsibility for the content of this article.

## Results

### Cohorts

The random 10% sample held 186,719 cycles from 20,882 users. After the exclusions, the general cohort held 51,159 cycles from 10,240 users, which started between January 2025 and September 2026 (Table 1; Figure S1).

**Table 1:** Characteristics of the cohorts.

| Characteristic | General cohort<sup>a</sup> | Main LH<sup>b</sup> cohort<sup>c</sup> | All LH-tested cycles<sup>d</sup> |
|---|---|---|---|
| Users | 10,240 | 1482 | 2415 |
| Cycles | 51,159 | 2368 | 4407 |
| Cycle length, days, median (IQR<sup>e</sup>) | 28 (26-31) | 29 (27-32) | 29 (27-33) |
| Cycles longer than 35 days, % | 10.1 | 12.4 | 14.9 |
| Users reporting irregular cycles, % | 20.2 | 23.7 | 24.7 |
| Users reporting PMOS<sup>f</sup>, % | 12.1 | 18.2 | 18.6 |
| Users whose goal was conception, % | 18.7 | 79.4 | 79.1 |
| Age under 25 years, % of users | 21.1 | 11.4 | 12.6 |
| Age 25-29 years, % of users | 31.4 | 39.1 | 39.6 |
| Age 30-34 years, % of users | 24.0 | 35.4 | 34.8 |
| Age 35-39 years, % of users | 12.8 | 12.1 | 11.0 |
| Age 40-44 years, % of users | 6.7 | 1.7 | 1.8 |
| Age 45 or over years, % of users | 4.1 | 0.3 | 0.3 |
| BMI<sup>g</sup>, kg/m<sup>2</sup>, median (IQR) | 24.4 (22.0-28.4) | 24.9 (22.1-29.1) | 24.9 (22.1-29.4) |

<sup>a</sup>A random 10% of users, with all of their eligible regular-wear cycles.
<sup>b</sup>LH: luteinizing hormone.
<sup>c</sup>LH-tested cycles with regular wear.
<sup>d</sup>Every eligible LH-tested cycle; the cohort used for the forecasts of menstruation.
<sup>e</sup>IQR: interquartile range.
<sup>f</sup>PMOS: polyendocrine metabolic ovarian syndrome.
<sup>g</sup>BMI: body mass index, from self-reported height and weight on 7 August 2026. Values of 15 to 50 kg/m<sup>2</sup> were kept, for 10,098, 1452, and 2372 users.

A positive LH test was logged in 5327 cycles from 2966 users. Excluding ineligible users and cycles left 4407 cycles from 2415 users, which started between May 2025 and October 2026. Of these, 2368 cycles from 1482 users had regular wear and formed the main LH cohort. The LH-based ovulation day fell on a median of cycle day 17, with an interquartile range (IQR) of 15 to 20.

### Sensitivity and positive predictive value

The algorithm confirmed ovulation in 2086 of the 2368 main-cohort cycles, a sensitivity of 88.1% (95% CI 86.8%-89.3%). For the PPV, 1260 of these 2086 OvuSense ovulation days (60.4%; 95% CI 58.2%-62.6%) fell within 1 day of the LH-based ovulation day, 1623 (77.8%; 95% CI 75.9%-79.6%) within 2 days, and 1780 (85.3%; 95% CI 83.7%-86.8%) within 3 days. The median difference was 0 days (IQR *−*1 to 1), and the MAE was 2.07 days (Figure 2A; Table S3; Supplementary Results S3). Over all 2368 cycles, with each unconfirmed cycle counted as outside 2 days, 1623 (68.5%; 95% CI 66.5%-70.4%) had an OvuSense ovulation day within 2 days.

**Figure 2:**
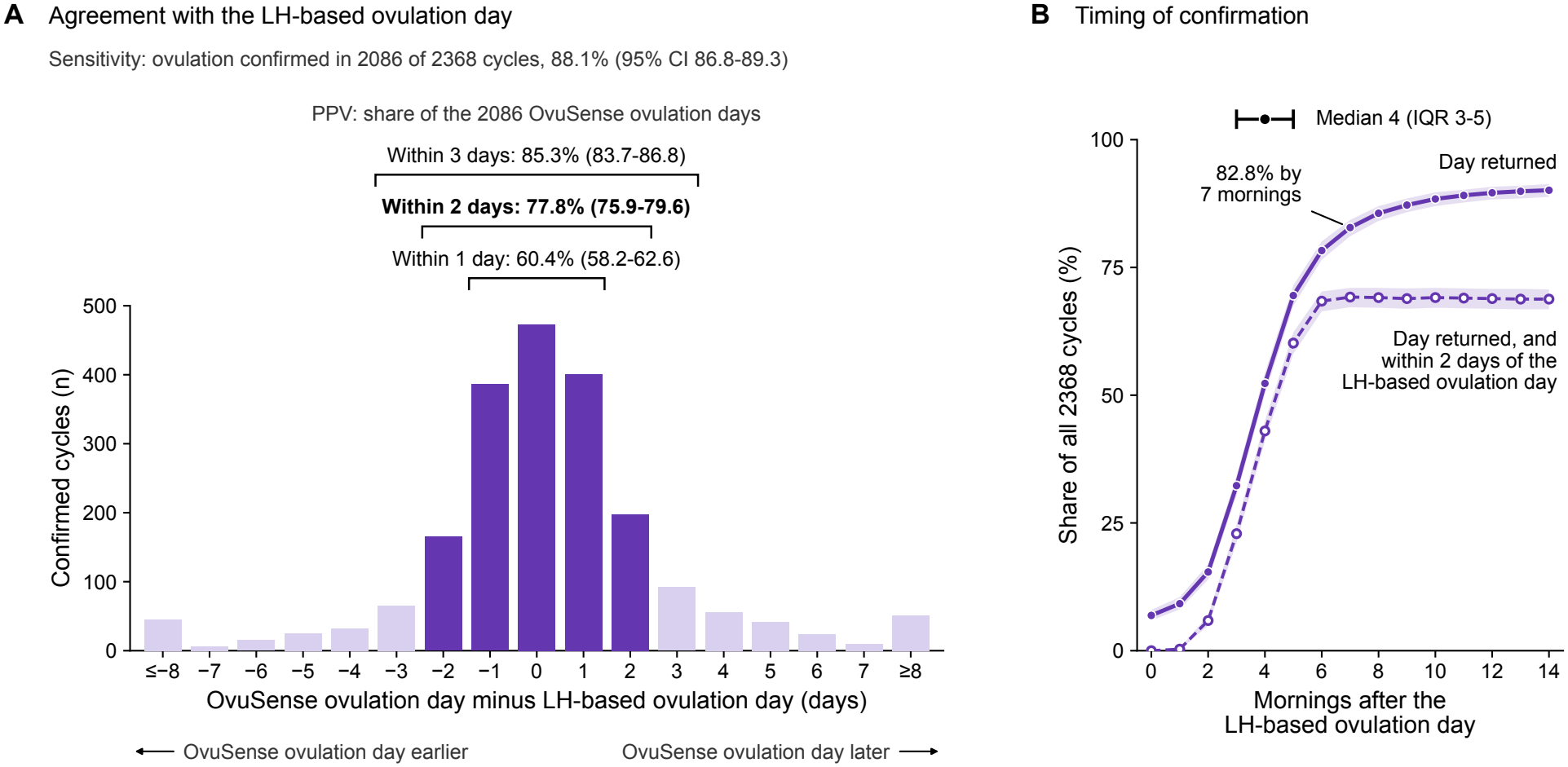
Agreement and timing in the main LH cohort. (A) OvuSense ovulation day minus LH-based ovulation day in the 2086 confirmed cycles. The line above the bars gives the sensitivity. Brackets give the PPV, the share of these cycles within 1, 2, and 3 days, with 95% CIs. Dark bars lie within 2 days, and the end bars hold differences of 8 days or more. (B) Share of the 2368 cycles in which the algorithm had returned a day (solid line), and a day within 2 days of the LH-based ovulation day (dashed line), by mornings after that day. Bands are 95% CIs. A returned day could later be withdrawn, so the solid line ends above the share confirmed at cycle close. The marker gives the median and IQR of the first morning on which a day was returned. IQR: interquartile range; LH: luteinizing hormone; PPV: positive predictive value.

In the additional analyses, the PPV within 2 days ranged from 73.0% (95% CI 67.4%-78.6%) in cycles with positive tests on 2 or more days to 79.8% (95% CI 78.0%-81.6%) under the phase-length rules (Figure S3; Table S3).

### Confirmation of ovulation and its timing

In the general cohort, which had no reference for ovulation, the algorithm confirmed ovulation in 41,885 of 51,159 cycles (81.9%; 95% CI 81.4%-82.4%; Table S4; Supplementary Results S3).

Days to confirmation had a median of 4 (IQR 4-4). Against the reference, the algorithm first returned a day a median of 4 mornings after the LH-based ovulation day (IQR 3-5). By 7 mornings after that day, a day had been returned in 1960 of the 2368 cycles (82.8%; 95% CI 81.1%-84.3%; Figure 2B).

### Irregular cycles, PMOS, and cycle length

Sensitivity and the PPV were both lower in users who reported irregular cycles or PMOS (Figure 3). In users who reported irregular cycles, the algorithm confirmed 444 of 521 cycles (85.2%), and 313 of the 444 OvuSense ovulation days (70.5%; 95% CI 66.0%-74.9%) fell within 2 days of the LH-based ovulation day. In users who reported regular cycles, these figures were 1642 of 1847 (88.9%) and 1310 of 1642 (79.8%; 95% CI 77.7%-81.7%). In users who reported PMOS, they were 345 of 415 (83.1%) and 251 of 345 (72.8%; 95% CI 67.7%-77.3%), against 1741 of 1953 (89.1%) and 1372 of 1741 (78.8%) in other users.

**Figure 3:**
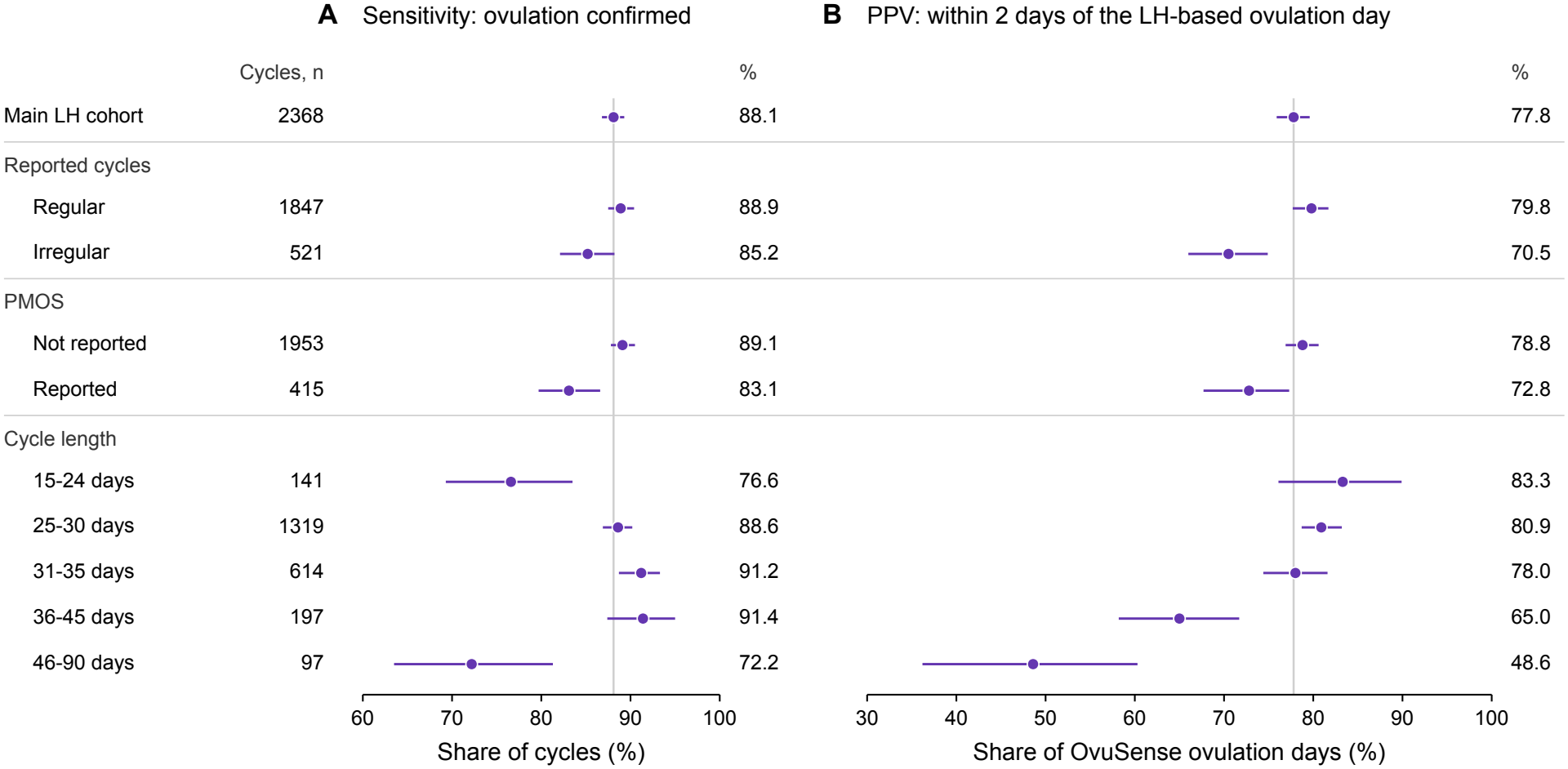
Sensitivity and positive predictive value by group in the main LH cohort. (A) Sensitivity: share of cycles in which ovulation was confirmed. (B) Positive predictive value: share of OvuSense ovulation days within 2 days of the LH-based ovulation day. Points are estimates, printed at the right of each panel, and bars are 95% CIs. Gray lines mark the value for the main cohort. Cycle regularity and PMOS were self-reported. LH: luteinizing hormone; PMOS: polyendocrine metabolic ovarian syndrome.

The PPV also fell as cycles grew longer. Within 2 days, it was 80.9% in cycles of 25 to 30 days, 65.0% in cycles of 36 to 45 days, and 48.6% in cycles of 46 to 90 days. Table S5 gives every group.

### Checks that include negative cycles

The algorithm confirmed ovulation in 2178 of the 50,819 noise-only cycles (4.3%; 95% CI 4.1%-4.5%), against 81.9% in the general cohort (Figure 4A; Table S6). In users who reported ovulation-suppressing contraception, it did so in 6047 of 25,331 cycles (23.9%; 95% CI 22.8%-24.9%).

**Figure 4:**
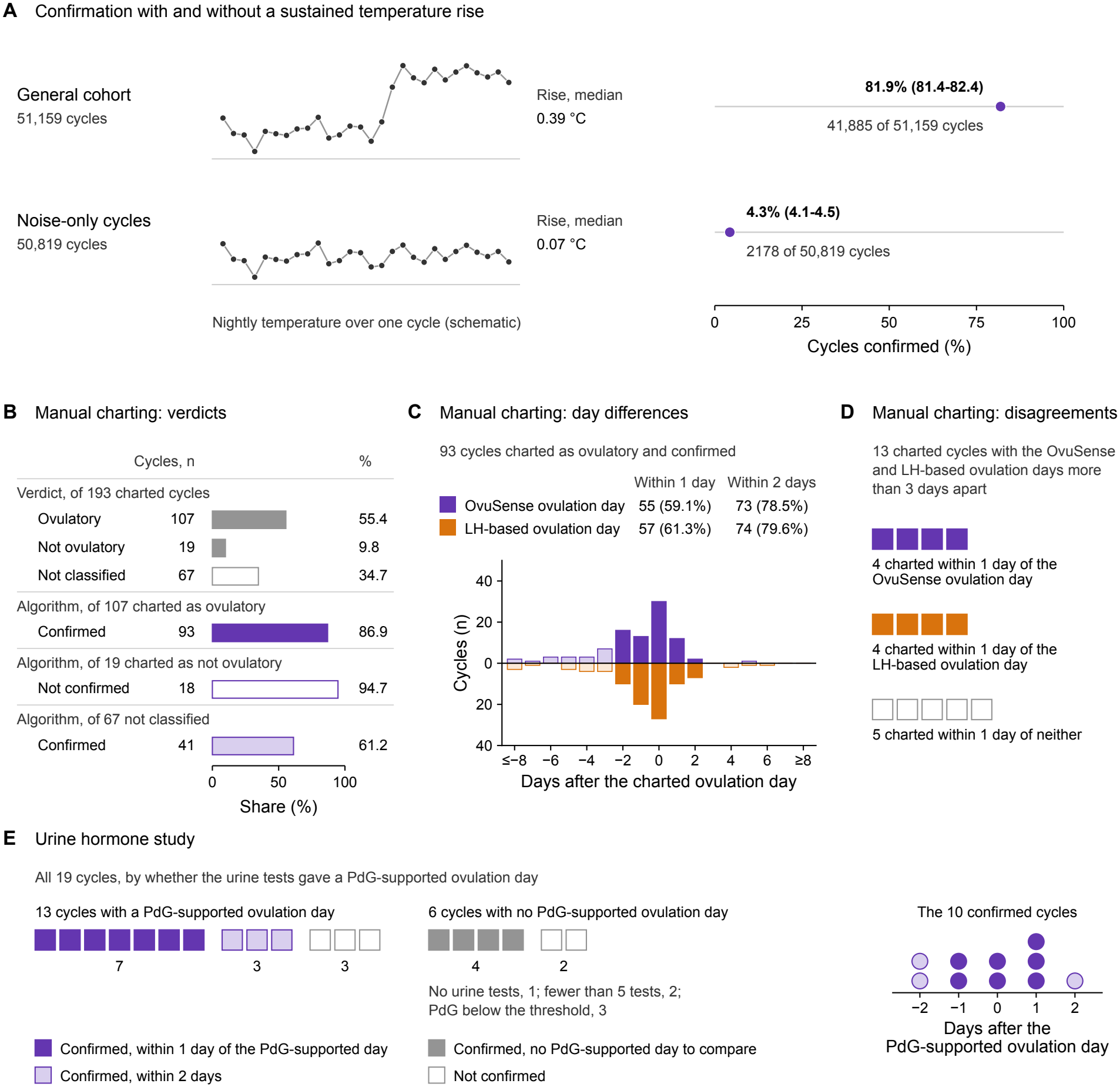
Noise-only cycles, manual charting, and the urine hormone study. (A) Share of cycles confirmed in the general cohort and in the noise-only cycles, rebuilt from the same nights without any sustained temperature rise. The traces are schematic, and Supplementary Methods S2 defines the rise. (B) Verdicts of manual charting in the 193 charted cycles, and what the algorithm returned. (C) OvuSense ovulation day (upward bars) and LH-based ovulation day (downward bars) minus the charted ovulation day, in the 93 confirmed cycles charted as ovulatory. Dark bars lie within 2 days. (D) The 13 cycles with a charted ovulation day among the 23 with OvuSense and LH-based ovulation days more than 3 days apart. (E) The 19 cycles of the urine hormone study. Dots give the OvuSense ovulation day minus the PdG-supported ovulation day. Each square is 1 cycle. LH: luteinizing hormone; PdG: pregnanediol glucuronide.

Against manual charting, the algorithm confirmed 93 of the 107 cycles charted as ovulatory and left unconfirmed 18 of the 19 charted as not ovulatory (Figure 4B). The other 67 charted cycles could not be classified, and the algorithm confirmed 41 of them. In the 93 confirmed cycles charted as ovulatory, the OvuSense ovulation day fell within 1 day of the charted ovulation day in 55 (59.1%) and within 2 days in 73 (78.5%). The LH-based ovulation day did so in 57 (61.3%) and 74 (79.6%; Figure 4C).

Where the OvuSense and LH-based ovulation days lay more than 3 days apart, the charted day fell within 1 day of the OvuSense ovulation day in 4 of 13 cycles and of the LH-based ovulation day in 4 (Figure 4D; Table S2).

In the urine hormone study, the algorithm confirmed ovulation in 10 of the 13 cycles with a PdG-supported ovulation day (Figure 4E). All 10 OvuSense ovulation days fell within 2 days of the PdG-supported day, and 7 within 1 day. The other 6 of the 19 cycles had no PdG-supported ovulation day. The urine tests were missing or too few in 3 of them, and PdG stayed below the threshold in the other 3. The algorithm confirmed ovulation in 2 cycles of each kind (Supplementary Results S3).

These checks do not estimate accuracy. The noise-only cycles were synthetic, adherence to contraception was not recorded, the charted cycles were chosen to over-represent disagreement, and the urine hormone study was small.

### Accuracy of the menstruation forecasts

In 3482 of the 4407 eligible LH-tested cycles, the algorithm returned an ovulation day before the next menstruation, first a median of 9 days before it (IQR 7-11). At confirmation, the calendar forecast fell within 2 days of the start of menstruation in 2064 of the 3482 cycles (59.3%) and the luteal-based forecast in 2295 (65.9%). The combined forecast did so in 2475 (71.1%; 95% CI 69.4%-72.7%; Figure 5A). It exceeded the calendar forecast by 11.8 percentage points (95% CI 10.3-13.4) and the luteal-based forecast by 5.2 points (95% CI 3.4-6.9). The model-combined forecast fell within 2 days in 2506 cycles (72.0%; 95% CI 70.3%-73.6%), 0.9 points more than the combined forecast (95% CI *−*0.0 to 1.8). Within 3 days, the combined forecast reached 82.1% and the calendar forecast 71.8%, with MAEs of 2.86 and 3.52 days (Figure S4; Table S7).

**Figure 5:**
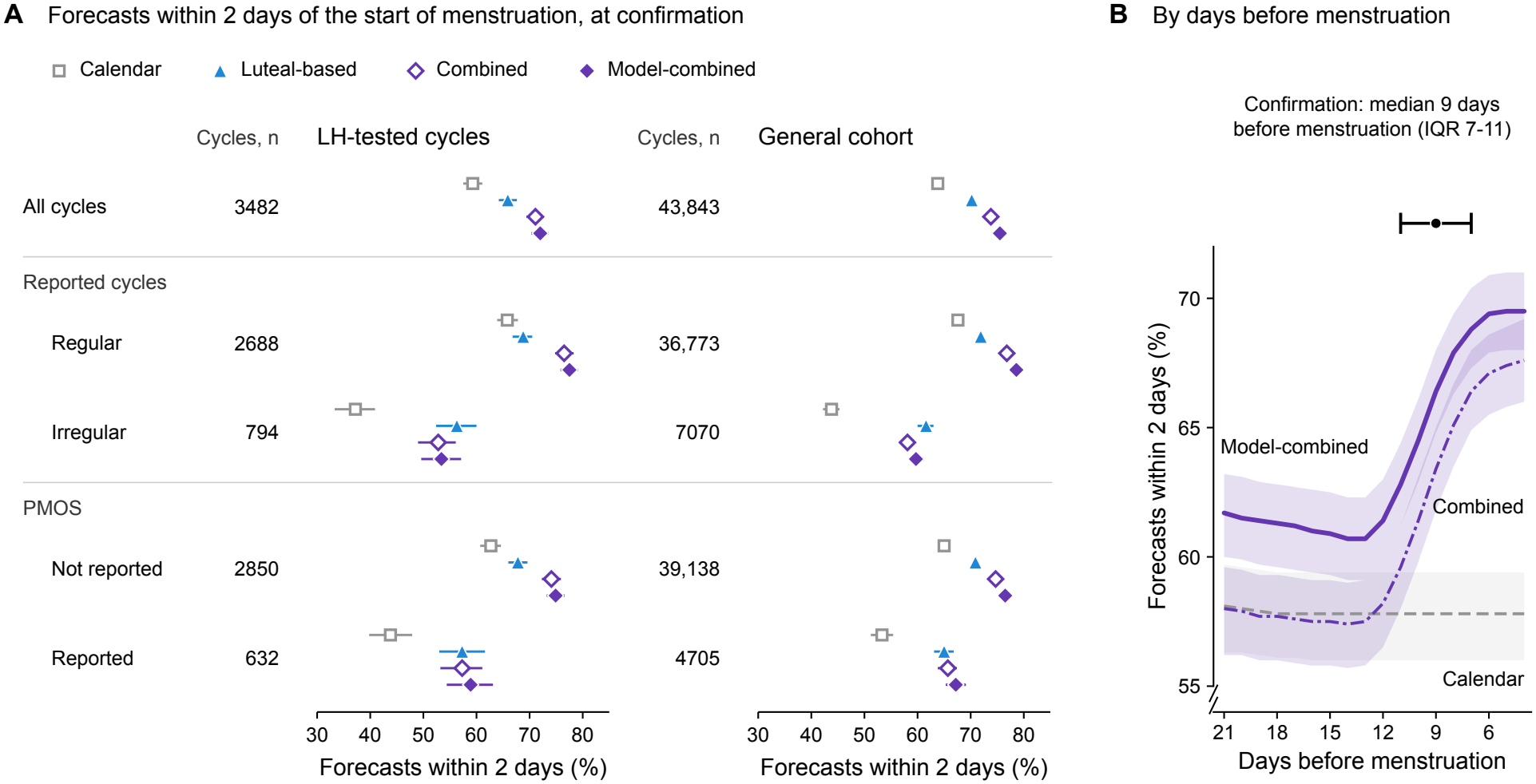
Forecasts of the next menstruation. (A) Share of forecasts within 2 days of the start of menstruation at confirmation, by group, in LH-tested cycles and in the general cohort. Bars are 95% CIs, some narrower than the points. The combined forecast is the mean of the calendar and luteal-based forecasts. The model-combined forecast replaces the calendar forecast in that mean with a model of cycle history. (B) Share within 2 days by days before the next menstruation, in the 4407 LH-tested cycles, or the 4382 to 4406 that had started by 16 to 21 days before. Until a cycle is confirmed, the combined forecast is the calendar forecast and the model-combined forecast is the model’s forecast. Bands are 95% CIs. The marker gives the median and IQR of confirmation. IQR: interquartile range; LH: luteinizing hormone; PMOS: polyendocrine metabolic ovarian syndrome.

The algorithm later withdrew its day in 120 of the 3482 cycles, and results were similar in the 3362 cycles still confirmed at cycle close (Supplementary Results S3). Over all 4407 cycles, the combined forecast pulled ahead of the calendar forecast from 11 days before menstruation (Figure 5B; Table S8).

The combined forecast exceeded the calendar forecast in every group (Figure 5A; Table S9). In users who reported irregular cycles, it fell within 2 days in 52.8% of cycles, against 37.2% for the calendar forecast. In that group, it did not exceed the luteal-based forecast, which fell within 2 days in 56.3% (combined minus luteal-based, *−*3.5 points; 95% CI *−*7.4 to 0.5).

In the general cohort, the algorithm returned an ovulation day before the next menstruation in 43,843 cycles. The combined forecast fell within 2 days in 32,338 of them (73.8%; 95% CI 73.2%-74.3%), against 27,966 (63.8%) for the calendar forecast (difference 10.0 points; 95% CI 9.5-10.4). The model-combined forecast reached 75.5%, a further 1.8 points (95% CI 1.5-2.0).

### Temperature sensor

In the water bath, the rings read a mean of 0.30 °C above the reference, and this offset was similar at every temperature (0.27 to 0.33 °C). Ring readings rose by 0.99 °C for each 1 °C in the reference (95% CI 0.98-1.01). Overnight, the offset was 0.37 °C (95% limits of agreement *−*0.72 to 1.46 °C), and the nightly means of ring and reference were closely correlated across 20 ring-nights (r=0.95; Figure S2). A steady offset does not affect an algorithm that reads changes in temperature.

## Discussion

### Principal findings

On finger temperature from a smart ring, the OvuSense algorithm confirmed ovulation in 88.1% of cycles with a positive LH test. It did so a median of 4 mornings after the LH-based ovulation day, and its PPV within 2 days of that day was 77.8%. It confirmed ovulation in 4.3% of cycles rebuilt without a temperature rise. About 9 days before menstruation, averaging a calendar forecast with a forecast from the OvuSense ovulation day raised the share of forecasts within 2 days by 10 to 12 percentage points over the calendar forecast alone. This gain held in the general cohort and in LH-tested cycles.

### Strengths and limitations

This validation runs from the sensor to the forecast. It covers the ring’s temperature sensor, the ovulation day against 3 kinds of reference (urinary LH tests, manual charting, and urinary PdG), false confirmations, and the forecast of menstruation. The main cohort holds about 2 and 2.7 times as many cycles as those of Thigpen et al. [14] and Wang et al. [15], and it kept irregular cycles, long cycles, and reported PMOS. We also scored the algorithm as it answers during the cycle, morning by morning.

The first limitation is the reference. Users performed and logged their own tests, and the last logged positive can fall before the end of the surge when a user stops testing after a first positive result. No cycle had transvaginal ultrasound, the reference standard for ovulation [3], or serum progesterone. The PPV may therefore understate or overstate how closely the algorithm dates ovulation. Self-administered LH tests also cannot show that a cycle was anovulatory, so the main cohort could not measure how often the algorithm correctly leaves such cycles unconfirmed.

Second, the LH-tested cycles are a selected sample. In the main cohort, 79.4% of users were trying to conceive, against 18.7% in the general cohort. Fewer were under 25 years and more reported PMOS (Table 1). In users under 25 years, the PPV within 2 days was 71.1% (95% CI 65.4%-76.7%; 242 confirmed cycles). Agreement is therefore less certain in younger users and in users who are not trying to conceive.

Third, regularity, PMOS, goal, and contraception were self-reported, and each user’s latest answers may differ from those that applied when a cycle was recorded.

### Comparison with prior work

The closest comparison is the wrist-worn algorithm of Wang et al. [15], which also ran during the cycle. It gave an estimate in 70.8% of cycles, and 73.8% of its estimates fell within 2 days of the LH-based day. The OvuSense algorithm confirmed more cycles, 88.1% with regular wear and 76.3% with any wear (Table S3). Its PPV within 2 days, 77.8% and 77.1%, was similar to that 73.8%.

Algorithms applied after the cycle has ended report closer agreement. The ring algorithm of Thigpen et al. [14] detected ovulation in 96.4% of 1155 cycles that met rules on phase length. In 87.9% of all those cycles, its day fell within 2 days of the reference. Under the same rules, the OvuSense algorithm did so in 71.3% of all cycles, with a PPV of 79.8% (Supplementary Results S2). An algorithm applied after the cycle can use the whole luteal phase, whereas one that answers during the cycle cannot. Only an ovulation day returned during the cycle, however, arrives in time to forecast the next menstruation.

Other wearable algorithms have also forecast menstruation. The wrist-worn algorithm placed 88.4% of its forecasts within 3 days, against 84% for its calendar forecast, in participants with at least 8 menstruations in the past year [15]. Here, in a cohort that kept irregular cycles and PMOS, the shares within 3 days were 82.1% and 71.8%, a larger gain. A smartwatch algorithm placed 68.2% of its forecasts within 2 days in 225 cycles [32], against 71.1% of 3482 here. A wrist-band algorithm reported accuracies of 75.0% in 270 cycles of women with regular cycles and 50.8% in 84 cycles of women with irregular cycles [33].

### Checks that include negative cycles

A noise-only cycle still holds runs of up to 4 warm nights and a small part of the rise after ovulation (Supplementary Methods S2). The algorithm may have responded to these remnants in some of the 4.3% of cycles that it confirmed.

In users who reported contraception, adherence was not recorded. Some of their cycles may therefore have been ovulatory, and the share confirmed is not a rate of false confirmation.

The interval from the LH surge to ovulation varies, and home tests can miss the start of the surge [3, 34]. An OvuSense ovulation day that disagrees with the LH-based day is therefore not necessarily wrong. In the charted cycles, the OvuSense ovulation day lay as close to the charted day as the LH-based day did. Ring records miss some nights, and under the strict rules a third of the charted cycles could not be classified. An algorithm applies one rule to every cycle, which has value if it adds no false confirmations. Manual charting reads the same temperatures as the algorithm, so their agreement is not independent, and its rules have not been validated on finger temperature.

The urine hormone study adds hormonal evidence that ovulation followed the LH peak. PdG showed that ovulation occurred without dating it independently of the LH peak.

### Irregular cycles and PMOS

Agreement fell where ovulation is hardest to establish by other means: in users who reported irregular cycles or PMOS, and in long cycles. Urinary LH tests are themselves less reliable in PMOS [3], so part of this fall may lie in the reference. Even so, the algorithm confirmed ovulation in more than 8 of 10 cycles of users who reported either.

### Forecasting menstruation from the OvuSense ovulation day

Confirmation arrives after the fertile window has closed, so it cannot time intercourse in the same cycle. It tells a user that ovulation occurred, which matters most when cycles are irregular. It also dates the luteal phase, and this sharpened the forecast of the next menstruation about 9 days in advance.

Each step from the OvuSense ovulation day to the forecast is documented arithmetic: a calendar forecast, the ovulation day plus the user’s luteal length, and the mean of the 2. The mean was more accurate than either forecast alone [30, 31]. These steps gave 11.8 of the 12.7 points gained over the calendar forecast in LH-tested cycles. A learned model of cycle history added the rest, so the gain does not depend on that model.

In irregular cycles, the luteal-based forecast alone was at least as accurate as the combined forecast (Table S9). A likely reason is that the calendar forecast rests on earlier cycle lengths, which predict poorly when cycle length varies widely. A rule that weights the 2 forecasts by cycle variability is a direction for further work.

## Conclusions

A temperature algorithm built for a skin-worn sensor placed 3 of 4 ovulation days within 2 days of the LH-based day when run on finger temperature from a ring. It confirmed ovulation in nearly 9 of 10 LH-tested cycles with regular wear, a median of 4 mornings after the LH-based day and without any test. It seldom confirmed ovulation in cycles rebuilt without a temperature rise. About 9 days before the next menstruation, averaging a calendar forecast with a forecast from its ovulation day placed 7 of 10 forecasts within 2 days, against 6 of 10 for the calendar forecast alone. A study against transvaginal ultrasound, the reference standard for ovulation, is the next step.

## Data Availability

The datasets analyzed during this study are not publicly available, to protect the privacy of the users. Aggregated data are available from the corresponding author on reasonable request. The algorithm and the analysis code are proprietary and are not publicly available.

## List of abbreviations

CI: confidence interval
IQR: interquartile range
LH: luteinizing hormone
MAE: mean absolute error
PCOS: polycystic ovary syndrome
PdG: pregnanediol glucuronide
PMOS: polyendocrine metabolic ovarian syndrome
PPV: positive predictive value
STARD: Standards for Reporting of Diagnostic Accuracy Studies

## Declarations

### Ethics approval and consent to participate

The Medstar Speciality Hospital Ethics Committee, Bengaluru, India (registration ECR/1324/Inst/KA/2019/RR-24) approved the study protocol on 19 September 2026. On 5 December 2026, it approved an amendment that covers the analyses reported here, including the manual charting and the urine hormone study, which the committee reviewed retrospectively. The analysis of user records was retrospective and involved no contact with users. Users had consented to research use of deidentified data through Ultrahuman’s privacy policy and terms of use [35, 36]. The approved protocol waives study-specific consent for this secondary analysis under Section 5.7 of the Indian Council of Medical Research’s 2017 National Ethical Guidelines. The volunteers of the urine hormone study and of the overnight sensor comparison gave written informed consent before data collection. Records were deidentified before research access. Neither the users nor the volunteers received compensation. The study followed the Declaration of Helsinki.

### Consent for publication

Not applicable. The article contains no identifying details, images, or videos of any individual person.

### Authors’ contributions

ND conceived the study with VN, designed the analyses, and wrote the first draft. SS curated the data and carried out the large-scale analyses. AS contributed to the study design and to the analyses. AG reviewed the statistical analysis and revised the manuscript. KD, AP, and RM developed the OvuSense algorithm, advised on its use and on fertility charting, and revised the manuscript. KD, a registered nurse with more than 20 years of experience in fertility and women’s health, performed the manual charting. VN supervised the study and revised the manuscript. All authors approved the final manuscript.

## Acknowledgements

We thank the users of the Ultrahuman Ring whose deidentified records made this study possible, and the volunteers who took part in the urine hormone study and the sensor comparison.

## Additional files

Additional file 1 (PDF, .pdf). Supplementary material. Supplementary methods, supplementary results, Figures S1-S4, and Tables S1-S9.

Additional file 2 (PDF, .pdf). STARD 2015 checklist. The completed checklist of the Standards for Reporting of Diagnostic Accuracy Studies, with the section of the article that reports each item.

