## Additional file 1 for "Ovulation confirmation and menstruation forecasting from smart ring temperature: a validation study"

#### Contents



- Supplementary Methods S1: temperature sensor.
- Supplementary Methods S2: noise-only cycles.
- Supplementary Methods S3: manual charting.
- Supplementary Methods S4: urine hormone study.
- Supplementary Methods S5: forecasts of the next menstruation.
- Supplementary Results S1: temperature sensor.
- Supplementary Results S2: phase-length rules.
- Supplementary Results S3: further results.
- Figures S1 to S4.
- Tables S1 to S9.
- References.



#### Supplementary Methods S1. Temperature sensor

We compared the temperature sensor of the Ultrahuman Ring with a reference thermometer, the iButton DS1921H (Maxim Integrated). This logger has been validated for skin temperature [1]. It has a resolution of 0.125 °C and took 1 reading every 5 minutes.

In a water bath, 5 sets were immersed together, each holding 1 reference thermometer and 2 rings. The bath was held at 5 temperatures between 32 and 41 °C, 1 per run, and we analyzed 3.75 to 6 hours of steady recording from each run. Overnight, 5 women each wore 2 rings and a reference thermometer taped to a finger during sleep, on 2 nights in August and September 2026. The 10 nights gave 74 hours of recording.

Each ring reading was paired with the nearest reference reading within 150 seconds. Overnight ring readings were first reduced to the median of each 5-minute interval. For each ring in each set or night, we calculated the mean offset, ring minus reference, and the standard deviation (SD) of the paired differences. In the bath, we regressed the mean ring reading on the mean reference reading across all rings, sets, and temperatures. Overnight, we calculated 95% limits of agreement [2] and compared nightly means.

### Supplementary Methods S2. Noise-only cycles

We built one noise-only cycle from each general-cohort cycle that had no logged positive LH test. Of the 51,159 general-cohort cycles, 310 had such a test. Another 30 had no nightly temperature value for the algorithm, so no noise-only cycle could be built from them. This left 50,819 noise-only cycles. For each night, we took the median of the 9 nightly temperatures centered on it, the night and 4 recorded nights on either side, or fewer at either end of the cycle. We replaced the night's temperature with the cycle's median plus the night's difference from that 9-night median. This removes any sustained shift, including the rise after ovulation. It keeps the night-to-night variation and short spikes in their original order. A run of up to 4 nights of elevated temperature survives, because it never forms the majority of a 9-night window. Wear time, signal quality, and timestamps were unchanged.

We checked what this step removed in the 40,181 cycles that the algorithm had confirmed in their original form and that had at least 4 nights of temperature in the 6 before the OvuSense ovulation day and 6 in the 10 after it, counting only nights of the same cycle. The rise was the mean of the 10 nights after the OvuSense ovulation day minus the mean of the 6 nights before it. Its median was 0.39 °C in the original cycles and 0.07 °C in their noise-only versions. The median absolute change between consecutive nights was 0.14 °C in both.

### Supplementary Methods S3. Manual charting

The charted cycles were LH-tested cycles in 2 sets of 100, with 1 cycle per user in each set. Set 1 required a positive test logged after negative tests. Set 2 required positive tests on 2 or more days. Each set was drawn to over-represent cycles in which the algorithm and the LH-based ovulation day disagreed (Table S2). Seven cycles met both conditions and were drawn into both sets. Each was counted once, with the charting from set 1, which left 193 distinct cycles from 189 users.

For each cycle, the chart showed one ring temperature per night by cycle day. This was the nightly value that the algorithm computes, so the chart and the algorithm read the same temperatures. The chart carried no user identifier, calendar date, LH result, or output of the algorithm, and case numbers were random. A trained reader charted every cycle under the rules below. The algorithm ran on the stored temperatures alone, so neither result could influence the other.

The 7 shared cycles were charted once in each set. The 2 verdicts were the same in 4 cycles: 3 were not ovulatory in both sets, and 1 was ovulatory in both, with the same charted day. The other 3 cycles could not be classified in one set. In the other set, 2 of them were not ovulatory and 1 was ovulatory.

The rules below predate this study. Scientists at viO HealthTech agreed them for earlier studies, to keep the charting consistent. They were adapted from basal body temperature charting, and no study has validated them on finger temperature. Throughout, “above the preceding 6” means above the highest of the preceding 6.

1. A cluster of 3 consecutive temperatures above the preceding 6 is considered a shift.

2. When those 3 are clearly at least 0.3 °C above the preceding 6, the ovulation day is the last of the 6 low nights, the day before the first high temperature.

3. When they are not, the window moves later along the curve until at least the third temperature reaches 0.3 °C above the preceding 6.

4. When rules 1 to 3 cannot be applied, one of the 6 low temperatures may be an outlier that lies above the coverline. It is ignored, and the 3 high temperatures must lie above the highest of the other 5, with the shift of 0.3 °C measured from that value.

5. In exceptional cases, 3 of 4 temperatures above the preceding 6 may count as a shift. Rules 4 and 5 are never combined in one cycle.

6. With nights missing between the last low and the first high temperature, the ovulation day is the day before the first recorded high temperature.

7. When usable nights cover the part of the cycle in which ovulation could occur, and no set of temperatures meets rules 1 to 5, the cycle is not ovulatory. When gaps or flat runs of nights are too large to say this, the cycle is unusable.

Each cycle received a verdict and a confidence. “Yes” meant a shift met rules 1 to 6, with the charted ovulation day from rule 2. “No” meant rule 7. “Cannot tell” meant that a shift did not clearly meet the rules. Unusable cycles were recorded as “cannot tell” with low confidence and a comment, and we excluded them, not counting them as negatives. We report both as cycles that could not be classified. Confidence described how easily the rules applied, not certainty about the answer. Applied strictly, the rules place some ovulation days later than the true day.

The three-over-six rule is that of the Sensiplan method [3, 4], and the algorithm’s developers used a 0.3 °C version of it as their reference [5]. Rules 1, 5, and the bar on combining rules 4 and 5 follow Sensiplan [4]. The coverline uses the highest of the low temperatures, as in McCarthy and Rockette [6]. Placing ovulation on the last low day matches McCarthy and Rockette [6] and Colombo and Masarotto [7]. Against ultrasound and LH, the three-over-six rise came about 0.9 days after ovulation [8]. In basal temperature records, the first raised reading followed ovulation by about 8 hours to 1 day [8, 9]. The 0.3 °C threshold is stricter than Sensiplan’s 0.2 °C [4]. Stricter thresholds classify fewer charts as biphasic [6], and a 0.3 °C rule missed 5.3% of ovulatory cycles confirmed by ultrasound [10]. On basal body temperature, charting misjudged whether ovulation occurred in at least 6.8% of cycles [11]. The absence of a shift is a sign of anovulation, not proof [10, 11]. The rule on missing nights is our own.

#### Supplementary Methods S4. Urine hormone study

The urine hormone study ran in 2024. Its PdG-supported ovulation day was the day after the highest LH value in the cycle, whatever that value. It counted only if the cycle had at least 5 tests and PdG reached 5 µg/mL on at least 1 of them within the next 10 days.

#### Supplementary Methods S5. Forecasts of the next menstruation

The forecasts were built in steps, each resting on a documented method.

*Calendar forecast.* This forecast added the median length of the user's last 6 cycles to the cycle start. It used only cycles of 15 to 45 days that began within the previous 183 days. Without such a cycle, it used the typical cycle length reported at setup, capped at 34 days.

*Luteal-based forecast.* This forecast added the user's own luteal length to the ovulation day that the algorithm returned at confirmation. Luteal lengths came from the user's earlier confirmed cycles. Each was the number of days from the OvuSense ovulation day to the next menstruation, kept when 5 to 25 days. The user's luteal length was the weighted median of the last 6, with the 3 most recent counted twice. Without any earlier luteal length, it was 13 days. The forecast cycle length was held between 15 days and the longer of 45 days and the user's longest earlier cycle.

*Combined forecast.* This forecast was the mean of the calendar and luteal-based forecasts, rounded half up to a whole day. An equally weighted mean is the simplest way to combine 2 forecasts, and it often matches weighted schemes [12, 13]. Until a cycle was confirmed, the combined forecast was the calendar forecast.

*Day-1 model and model-combined forecast.* The day-1 model is a gradient-boosted tree model that predicts the length of a cycle on its first day. Its 41 inputs came only from the user's earlier cycles, setup answers, and age. They included earlier cycle lengths, earlier OvuSense ovulation days, the luteal lengths that followed, reported regularity and conditions, and the typical cycle length given at setup. The model used absolute-error loss, a learning rate of 0.1, at most 15 leaves per tree, at least 50 cycles per leaf, and up to 500 trees. It was trained on 1,604,732 cycles from 134,721 users who had logged no LH test, were recorded as female, met the age rule of the cohorts, and had at least 4 consecutive cycles of 15 to 90 days. Users in the random sample from which the general cohort was drawn were left out of training. The model-combined forecast was the mean of the day-1 model forecast and the luteal-based forecast, rounded half up to a whole day. Until a cycle was confirmed, it was the day-1 model forecast.

On any morning, a forecast earlier than the next day moved to the next day.

#### Supplementary Results S1. Temperature sensor

In the water bath, the rings read a mean of 0.30 °C above the reference (50 ring-by-set means from 3181 paired readings). The mean offset was similar at every bath temperature (0.27 to 0.33 °C; Figure S2). The slope of ring on reference readings was 0.99 (95% CI 0.98-1.01), and the median SD of the paired differences was 0.07 °C. Mean offsets differed between sets (0.16 to 0.55 °C) and followed the reference thermometer when rings changed sets. The run notes record an unsteady bath or reference thermometer in 5 of the 25 recordings, and the widest scatter in Figure S2A comes from these. Without them, the mean offset was 0.30 °C and the slope 1.00 (95% CI 0.99-1.02).

Overnight, the rings read a mean of 0.37 °C above the reference (1751 paired readings; 95% limits of agreement −0.72 to 1.46 °C), and 86.4% of readings were within 1 °C. Nightly means of ring and reference were closely correlated across the 20 ring-nights (r=0.95; 95% CI 0.81-0.98). Across all paired readings, the correlation was 0.86. Within a night, agreement was looser, with a median correlation of 0.85 and a median SD of the differences of 0.44 °C. Two rings worn on the same night differed from each other by as much (median SD of their difference 0.44 °C), against 0.05 °C in the bath. Much of the spread overnight therefore comes from where each device sits on the hand.

The algorithm reads changes in a wearer's nightly temperature, so a steady offset between the ring and the reference does not affect it. The overnight comparison was small, with 10 nights from 5 women.

#### Supplementary Results S2. Phase-length rules

The ring algorithm of Thigpen et al. [14] was evaluated only in cycles that met rules on phase length. To compare on similar cycles, we applied the same rules to the main LH cohort: a follicular phase of 10 to 90 days, counted from cycle day 1 through the LH-based ovulation day, and a luteal phase of 8 to 20 days, counted from the day after the LH-based ovulation day to the day before the next menstruation.

Under these rules, 2220 of the 2368 cycles remained. The algorithm confirmed 1983 of them (89.3%; 95% CI 88.1%-90.6%), and 1583 of the OvuSense ovulation days (79.8%; 95% CI 78.0%-81.6%) fell within 2 days of the LH-based ovulation day, with an MAE of 1.78 days. Over all 2220 cycles, with each unconfirmed cycle counted as outside 2 days, 71.3% had an OvuSense ovulation day within 2 days (95% CI 69.4%-73.3%). Within 3 days, the share of OvuSense ovulation days was 87.3% (95% CI 85.8%-88.8%). Table S3 gives these results beside the other additional analyses.

#### Supplementary Results S3. Further results

*Agreement with the LH tests and timing.* In the main LH cohort, positive tests were logged on 1 day in 2057 cycles and on 2 or more days in 311. In the 2039 LH-tested cycles without regular wear, the algorithm confirmed ovulation less often, in 1276 (62.6%; 95% CI 60.5%-64.7%). In the main LH cohort, the OvuSense ovulation day was 2 or more days later than the LH-based ovulation day in 22.7% of confirmed cycles and 2 or more days earlier in 16.9%.

The algorithm returned a day on some morning in 2156 of the 2368 main-cohort cycles. Days to confirmation was 4 in 69.0% of these cycles, 3 in 13.8%, and 5 in 15.2%. The algorithm later withdrew its day in 3.2% of them (95% CI 2.5%-4.0%), which left the 2086 confirmed cycles. In the confirmed cycles, the day first returned was the OvuSense ovulation day in 79.7% and lay within 1 day of it in 96.6%. The first day was returned a median of 9 days before the next menstruation, with an interquartile range (IQR) of 8 to 11. In the general cohort, the OvuSense ovulation day fell a median of 13 days before the next menstruation (IQR 11-14).

*Manual charting.* In the 93 confirmed cycles charted as ovulatory, the OvuSense ovulation day fell within 3 days of the charted ovulation day in 80, with an MAE of 2.05 days. The LH-based ovulation day did so in 78, with an MAE of 2.11 days. Over all 107 cycles charted as ovulatory, the LH-based ovulation day fell within 1 day of the charted ovulation day in 62 and within 2 days in 82. In the 93 confirmed cycles, the charted ovulation day lay nearer the OvuSense ovulation day than the LH-based ovulation day in 28 and nearer the LH-based ovulation day in 32. These counts were 17 and 16 of 47 cycles in set 1, and 11 and 16 of 46 cycles in set 2 (Table S2).

*Urine hormone study.* In the 10 confirmed cycles with a PdG-supported ovulation day, the OvuSense ovulation day differed from it by $-2$ to 2 days (median 0). In 4 of the 13 cycles with a PdG-supported ovulation day, the highest LH value was below 5 mIU/mL. Of the 6 cycles without such a day, 1 had no urine tests, 2 had fewer than 5 tests, and 3 had PdG below 5 µg/mL in the 10 days after the LH peak. The algorithm confirmed ovulation in 1, 1, and 2 of these cycles.

*Forecasts.* The algorithm later withdrew its day in 120 of the 3482 LH-tested cycles in which it had returned a day before the next menstruation. In the 3362 still confirmed at cycle close, the combined forecast fell within 2 days in 2410 (71.7%; 95% CI 70.0%-73.4%) and the calendar forecast in 2011 (59.8%). Over all 4407 eligible LH-tested cycles, at 7 days before menstruation, the combined forecast fell within 2 days in 66.4% of cycles, against 57.8% for the calendar forecast (difference 8.7 points; 95% CI 7.6-9.8). The model-combined forecast reached 68.8% (Table S8).

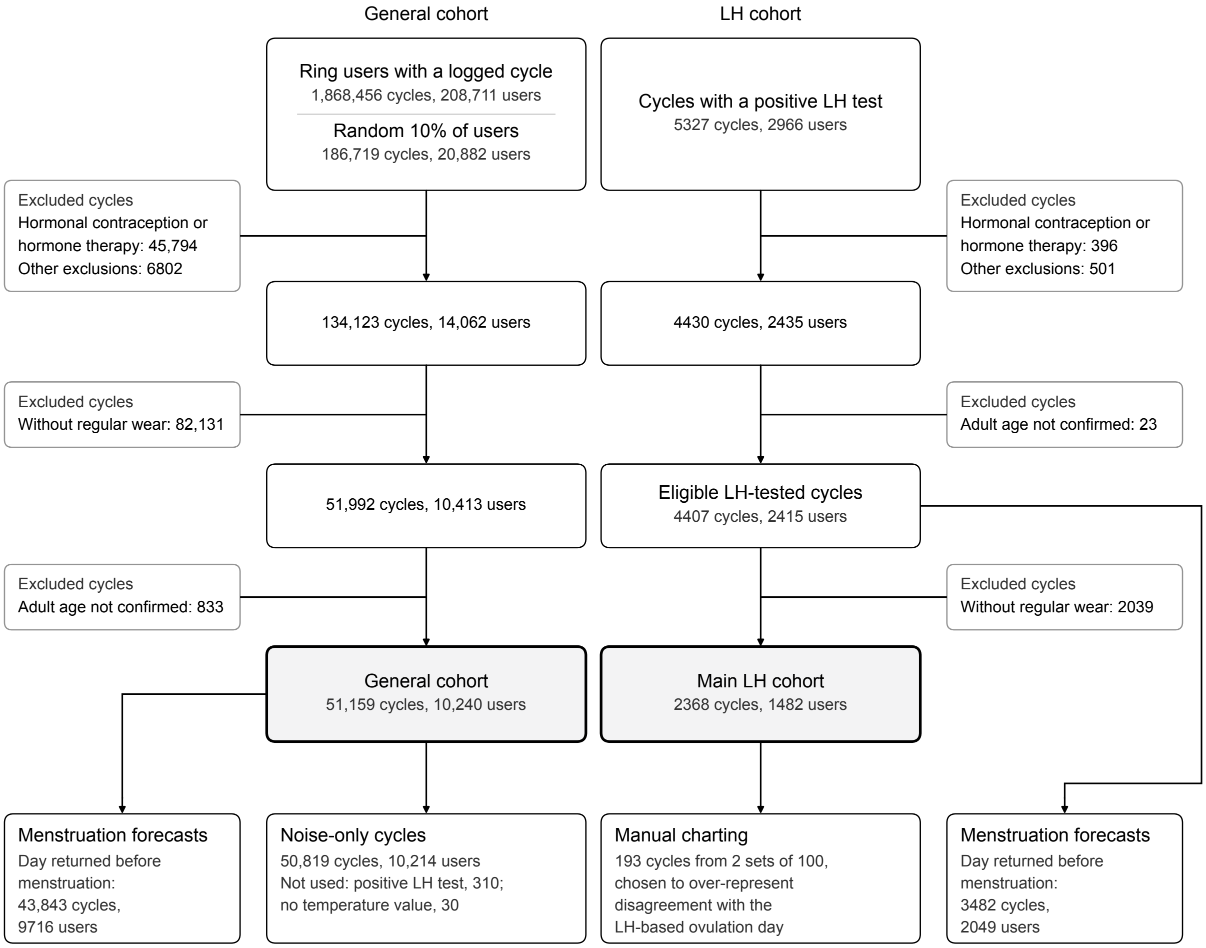


Figure S1: Cycles and users at each step of cohort selection. The top box of the general cohort holds users with at least 30 nights of ring data and a completed cycle that started between January 2025 and September 2026. Counts in the side boxes are cycles. Other exclusions are those listed in the Methods. Age was self-reported in whole years, and a cycle was kept only when that age confirmed that the user was 18 years or older when it began. The bottom row gives the cycles used by the further analyses. LH: luteinizing hormone.

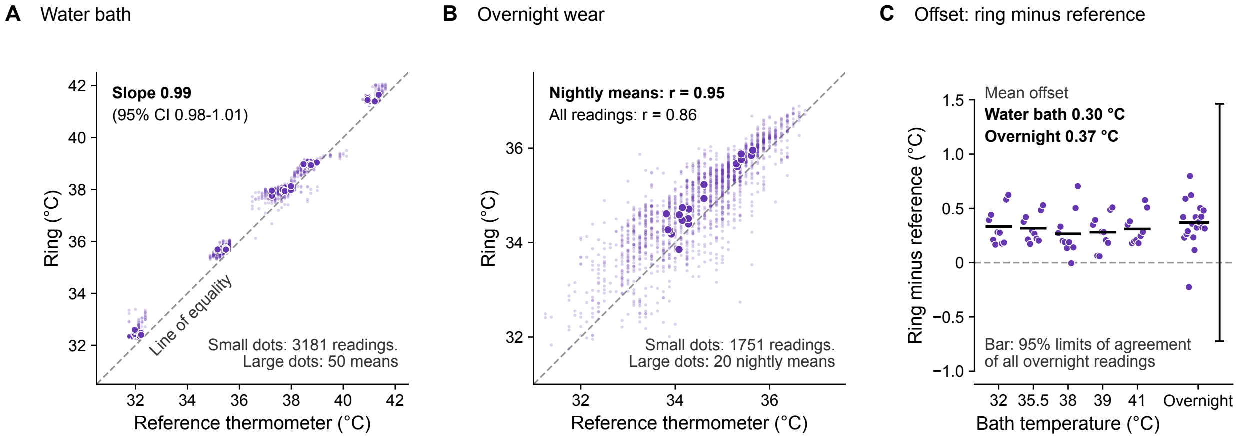


Figure S2: The ring's temperature sensor against a reference thermometer. (A) Water bath: ring against reference readings at 5 bath temperatures, with 5 sets of 2 rings at each. Small dots are the 3181 paired readings, and large dots are the 50 means, 1 for each ring in each set. The dashed line marks equality. (B) Overnight wear, in 5 women on 2 nights each with 2 rings: small dots are the 1751 paired readings, 1 every 5 minutes, and large dots are the 20 nightly means. (C) Offset, ring minus reference: 1 point per ring and set at each bath temperature and 1 per ring-night overnight. Black bars are means, and the vertical bar gives the 95% limits of agreement of all overnight readings. CI: confidence interval.

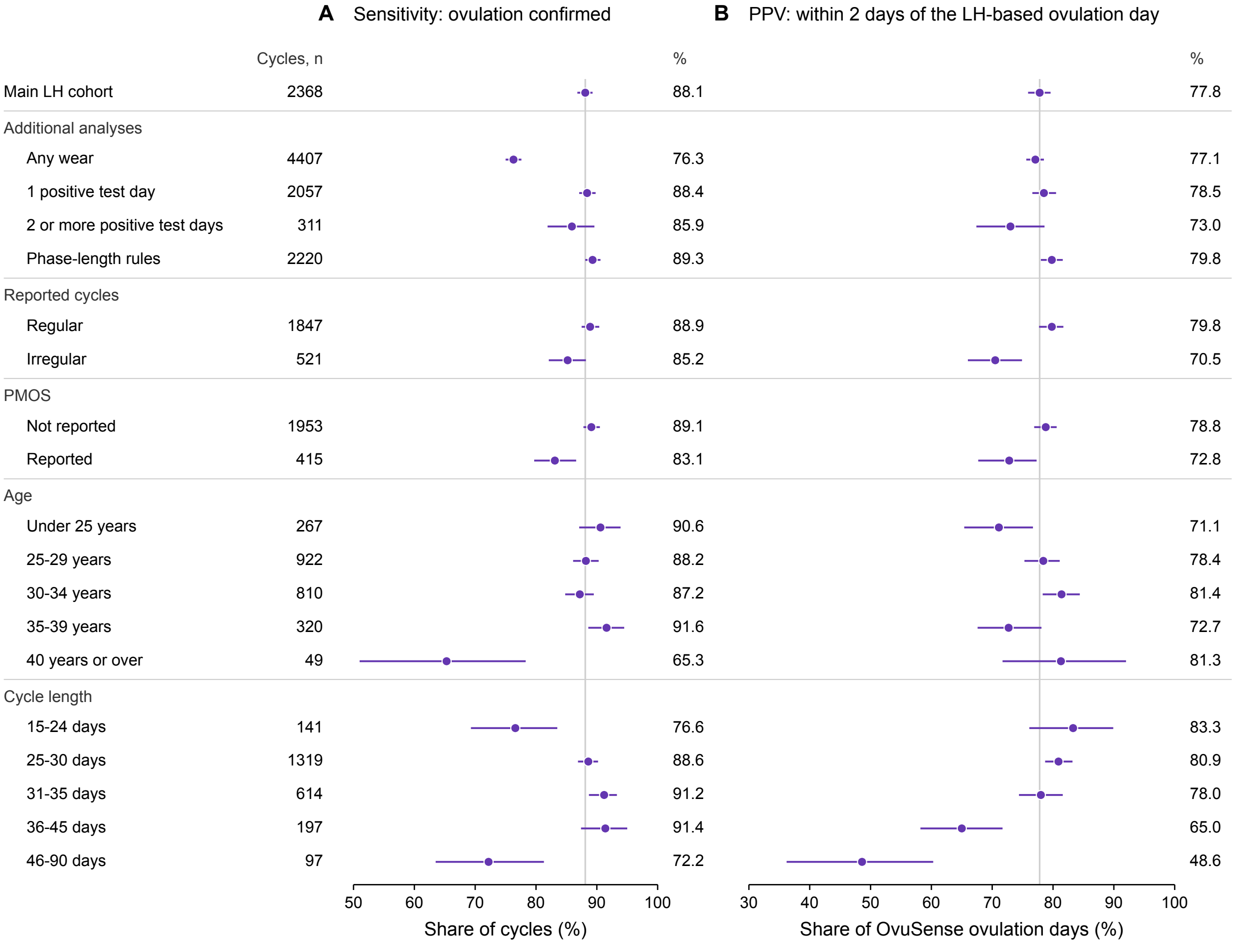


Figure S3: Sensitivity and positive predictive value in the main LH cohort, in the additional analyses, and by group. (A) Sensitivity: share of cycles in which ovulation was confirmed. (B) Positive predictive value: share of OvuSense ovulation days within 2 days of the LH-based ovulation day. Points are estimates, printed at the right of each panel, and bars are 95% CIs. Gray lines mark the value for the main cohort. Tables S3 and S5 give the values. LH: luteinizing hormone; PMOS: polyendocrine metabolic ovarian syndrome.

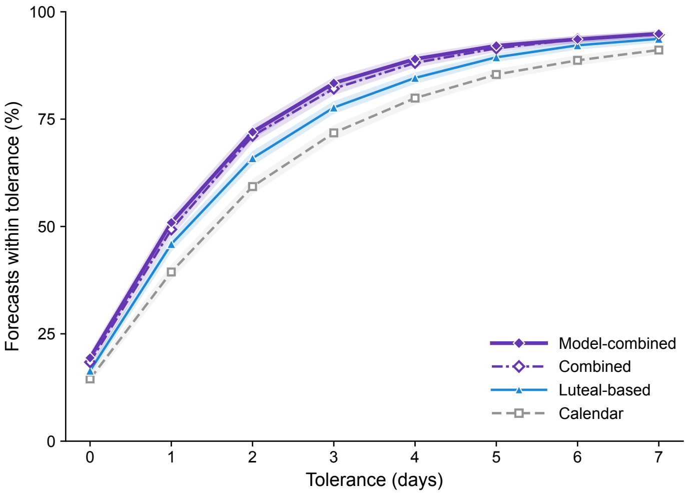


Figure S4: Share of forecasts of the next menstruation within each tolerance at confirmation, in the 3482 LH-tested cycles with an ovulation day returned before menstruation. Bands are 95% CIs. Table S1 defines the 4 forecasts. LH: luteinizing hormone.

Table S1: Terms used in the article.

| Term | Definition |
| --- | --- |
| OvuSense ovulation day | The ovulation day that the algorithm returned on the last morning of the cycle. A cycle with such a day is confirmed. |
| At confirmation | On the first morning of the cycle on which the algorithm returned an ovulation day. |
| Days to confirmation | The number of days from the ovulation day that the algorithm first returned to the morning on which it returned it. |
| LH-based ovulation day | The day after the last positive urinary LH test logged in the cycle. The reference for ovulation. |
| Sensitivity | The share of LH-tested cycles in which the algorithm confirmed ovulation. |
| Positive predictive value (PPV) | The share of OvuSense ovulation days within 1, 2, or 3 days of the LH-based ovulation day. It counts only errors in timing. |
| Negative cycle | A cycle in which no confirmation was expected. Four checks included such cycles: noise-only cycles, the cycles of users who reported ovulation-suppressing contraception, manual charting, and the urine hormone study. |
| Regular wear | A ring record on at least 90% of the cycle's nights. |
| Noise-only cycle | A cycle rebuilt to keep its night-to-night variation in temperature without any sustained shift. |
| Charted ovulation day | The ovulation day marked by manual charting: the last low night before 3 consecutive nightly temperatures above the highest of the preceding 6, with the third at least 0.3 °C above that value. |
| PdG-supported ovulation day | The day after the highest LH value in a cycle of the urine hormone study, counted only when PdG reached 5 µg/mL within the next 10 days. |
| Calendar forecast | Cycle start plus the median length of the user's last 6 cycles. |
| Luteal-based forecast | The ovulation day returned at confirmation plus the user's usual luteal length. |
| Combined forecast | The mean of the calendar and luteal-based forecasts, issued at confirmation. |
| Day-1 model forecast | A forecast of the next menstruation, made on cycle day 1 by a gradient-boosted model of earlier cycle lengths, earlier OvuSense ovulation days, setup answers, and age. |
| Model-combined forecast | The mean of the day-1 model and luteal-based forecasts, issued at confirmation. |

Where the meaning is clear, the text shortens the 4 ovulation days to the OvuSense day, the LH-based day, the charted day, and the PdG-supported day. LH, luteinizing hormone; PdG, pregnanediol glucuronide.

Table S2: Manual charting, by set and by how the OvuSense ovulation day compared with the LH-based ovulation day. Set 1 required a positive test logged after negative tests, and set 2 positive tests on 2 or more days; set 2 is shown without the 7 cycles that were also in set 1. “Nearer” compares the charted ovulation day’s distance from the OvuSense ovulation day and from the LH-based ovulation day; cycles at equal distance are in neither column. LH, luteinizing hormone; n/a, not applicable.

| OvuSense against the LH-based ovulation day | Set | Cycles, n | Charted as ovulatory, n | Charted day within 1 day of the LH-based day, n | Charted day within 1 day of the OvuSense day, n | Charted day nearer the OvuSense day, n | Charted day nearer the LH-based day, n | Charted as not ovulatory, n |
| --- | --- | ---: | ---: | ---: | ---: | ---: | ---: | ---: |
| Within 1 day | 1 | 40 | 31 | 21 | 20 | 7 | 10 | 0 |
| | 2 | 41 | 28 | 22 | 20 | 5 | 9 | 1 |
| | Both | 81 | 59 | 43 | 40 | 12 | 19 | 1 |
| 2 or 3 days apart | 1 | 17 | 11 | 4 | 5 | 7 | 4 | 0 |
| | 2 | 14 | 10 | 6 | 6 | 3 | 3 | 0 |
| | Both | 31 | 21 | 10 | 11 | 10 | 7 | 0 |
| More than 3 days apart | 1 | 11 | 5 | 2 | 2 | 3 | 2 | 0 |
| | 2 | 12 | 8 | 2 | 2 | 3 | 4 | 0 |
| | Both | 23 | 13 | 4 | 4 | 6 | 6 | 0 |
| Not confirmed | 1 | 32 | 9 | 4 | n/a | n/a | n/a | 11 |
| | 2 | 26 | 5 | 1 | n/a | n/a | n/a | 7 |
| | Both | 58 | 14 | 5 | n/a | n/a | n/a | 18 |

Table S3: Sensitivity and positive predictive value (PPV) against the LH-based ovulation day in the main LH cohort and in the additional analyses. Sensitivity is the share of cycles confirmed, and the PPV the share of OvuSense ovulation days within each tolerance of the LH-based ovulation day. Intervals come from a bootstrap that resampled users. The phase-length rules are described in Supplementary Results S2. LH, luteinizing hormone; MAE, mean absolute error.

| | | | PPV: OvuSense ovulation day within, % of confirmed cycles (95% CI) | | | |
| --- | ---: | --- | --- | --- | --- | --- |
| Cohort | Cycles, n | Sensitivity: confirmed, % (95% CI) | 1 day | 2 days | 3 days | MAE, days |
| Main LH cohort | 2368 | 88.1 (86.8-89.3) | 60.4 (58.2-62.6) | 77.8 (75.9-79.6) | 85.3 (83.7-86.8) | 2.07 |
| **Additional analyses** | | | | | | |
| Any wear | 4407 | 76.3 (75.0-77.6) | 58.6 (56.8-60.2) | 77.1 (75.6-78.5) | 84.5 (83.3-85.8) | 2.23 |
| 1 positive test day | 2057 | 88.4 (87.1-89.8) | 60.5 (58.1-62.8) | 78.5 (76.6-80.5) | 85.9 (84.2-87.5) | 2.02 |
| 2 or more positive test days | 311 | 85.9 (81.9-89.6) | 59.9 (53.7-66.1) | 73.0 (67.4-78.6) | 81.6 (76.9-86.1) | 2.45 |
| Phase-length rules | 2220 | 89.3 (88.1-90.6) | 62.0 (59.8-64.1) | 79.8 (78.0-81.6) | 87.3 (85.8-88.8) | 1.78 |

Table S4: Share of cycles confirmed in the general cohort, by group. Values are percentages with 95% confidence intervals. PMOS, polyendocrine metabolic ovarian syndrome, formerly polycystic ovary syndrome.

| Group | Cycles, n | Users, n | Confirmed, % (95% CI) |
| --- | ---: | ---: | --- |
| All cycles | 51,159 | 10,240 | 81.9 (81.4-82.4) |
| Reported regular cycles | 42,030 | 8167 | 84.0 (83.4-84.5) |
| Reported irregular cycles | 9129 | 2073 | 72.3 (70.7-73.8) |
| No PMOS reported | 45,402 | 9002 | 82.6 (82.0-83.1) |
| PMOS reported | 5757 | 1238 | 76.4 (74.7-78.1) |
| Age under 25 years | 10,089 | 2159 | 78.6 (77.2-79.8) |
| Age 25-29 years | 16,116 | 3218 | 82.0 (81.1-82.9) |
| Age 30-34 years | 12,331 | 2453 | 84.4 (83.5-85.3) |
| Age 35-39 years | 6893 | 1310 | 84.1 (82.9-85.4) |
| Age 40-44 years | 3718 | 682 | 83.2 (81.3-85.0) |
| Age 45 years or over | 2012 | 418 | 71.9 (68.6-75.0) |
| Goal: conception | 8565 | 1912 | 83.2 (82.0-84.3) |
| Goal: period monitoring | 42,594 | 8328 | 81.6 (81.1-82.2) |
| Cycle of 15-24 days | 5259 | 2670 | 65.8 (64.2-67.4) |
| Cycle of 25-30 days | 31,070 | 8197 | 85.2 (84.6-85.7) |
| Cycle of 31-35 days | 9684 | 4622 | 84.3 (83.5-85.2) |
| Cycle of 36-45 days | 3331 | 2121 | 77.2 (75.6-78.8) |
| Cycle of 46-90 days | 1815 | 1397 | 67.4 (65.1-69.7) |

Table S5: Sensitivity and positive predictive value (PPV) against the LH-based ovulation day by group, main LH cohort. Values are percentages with 95% confidence intervals. Setup answers are the users' latest answers. LH, luteinizing hormone; MAE, mean absolute error; PMOS, polyendocrine metabolic ovarian syndrome.

| | | | | PPV: within, % of confirmed cycles (95% CI) | | | |
|---|---|---|---|---|---|---|---|
| Group | Cycles, n | Users, n | Sensitivity: confirmed, % (95% CI) | 1 day | 2 days | 3 days | MAE, days |
| All cycles | 2368 | 1482 | 88.1 (86.8-89.3) | 60.4 (58.2-62.6) | 77.8 (75.9-79.6) | 85.3 (83.7-86.8) | 2.07 |
| Reported regular cycles | 1847 | 1131 | 88.9 (87.5-90.4) | 62.2 (59.8-64.6) | 79.8 (77.7-81.7) | 87.2 (85.6-88.8) | 1.82 |
| Reported irregular cycles | 521 | 351 | 85.2 (82.1-88.2) | 53.6 (48.8-58.1) | 70.5 (66.0-74.9) | 78.4 (74.4-82.3) | 2.99 |
| No PMOS reported | 1953 | 1213 | 89.1 (87.8-90.5) | 61.1 (58.7-63.4) | 78.8 (76.9-80.6) | 86.4 (84.8-87.9) | 1.97 |
| PMOS reported | 415 | 269 | 83.1 (79.7-86.6) | 57.1 (51.8-62.4) | 72.8 (67.7-77.3) | 80.0 (75.2-84.3) | 2.57 |
| Age under 25 years | 267 | 169 | 90.6 (87.1-93.9) | 52.5 (46.0-59.0) | 71.1 (65.4-76.7) | 78.9 (73.4-83.9) | 3.05 |
| Age 25-29 years | 922 | 580 | 88.2 (86.1-90.3) | 59.9 (56.5-63.2) | 78.4 (75.3-81.1) | 85.9 (83.4-88.3) | 1.99 |
| Age 30-34 years | 810 | 524 | 87.2 (84.8-89.5) | 63.7 (60.1-67.3) | 81.4 (78.3-84.4) | 87.8 (85.3-90.3) | 1.88 |
| Age 35-39 years | 320 | 179 | 91.6 (88.6-94.5) | 59.4 (53.5-65.0) | 72.7 (67.6-78.1) | 82.6 (78.5-86.5) | 1.99 |
| Age 40 years or over | 49 | 30 | 65.3 (51.0-78.3) | 68.8 (58.1-82.8) | 81.3 (71.7-92.0) | 90.6 (80.8-100.0) | 1.75 |
| Goal: conception | 1904 | 1176 | 88.6 (87.1-89.9) | 60.4 (57.9-62.8) | 77.6 (75.5-79.8) | 84.7 (82.9-86.5) | 2.11 |
| Goal: period monitoring | 464 | 306 | 86.2 (82.8-89.3) | 60.5 (55.3-65.3) | 78.5 (75.1-82.2) | 88.0 (85.1-91.0) | 1.91 |
| Cycle of 15-24 days | 141 | 132 | 76.6 (69.3-83.5) | 69.4 (60.5-77.9) | 83.3 (76.1-89.9) | 89.8 (83.7-95.0) | 1.34 |
| Cycle of 25-30 days | 1319 | 915 | 88.6 (86.9-90.2) | 63.2 (60.5-65.9) | 80.9 (78.7-83.2) | 89.0 (87.1-90.8) | 1.59 |
| Cycle of 31-35 days | 614 | 488 | 91.2 (88.7-93.3) | 60.5 (56.4-64.6) | 78.0 (74.4-81.6) | 83.8 (80.6-86.7) | 1.93 |
| Cycle of 36-45 days | 197 | 176 | 91.4 (87.4-95.0) | 46.7 (39.4-53.9) | 65.0 (58.2-71.7) | 74.4 (68.2-80.4) | 3.63 |
| Cycle of 46-90 days | 97 | 87 | 72.2 (63.5-81.3) | 34.3 (23.6-45.1) | 48.6 (36.2-60.3) | 58.6 (46.8-70.1) | 8.27 |
| LH-based ovulation day on cycle day 12 or earlier | 154 | 136 | 82.5 (76.0-88.1) | 59.8 (51.2-69.1) | 69.3 (61.0-77.1) | 76.4 (68.5-83.3) | 2.62 |
| LH-based ovulation day on cycle days 13-17 | 1240 | 851 | 87.8 (86.0-89.6) | 62.9 (60.0-65.7) | 80.4 (78.1-82.7) | 88.2 (86.2-90.0) | 1.65 |
| LH-based ovulation day on cycle days 18-22 | 670 | 529 | 90.6 (88.3-92.7) | 61.9 (58.0-65.7) | 79.7 (76.2-82.8) | 86.3 (83.4-88.9) | 1.86 |
| LH-based ovulation day on cycle day 23 or later | 304 | 256 | 86.5 (82.8-90.1) | 46.8 (40.7-53.0) | 66.5 (60.4-72.2) | 75.7 (70.3-80.8) | 4.03 |

Table S6: Checks that include negative cycles, in which no confirmation was expected.

| Measure | Value | | |
| --- | --- | --- | --- |
| **Noise-only cycles**[a] | | | |
| Cycles confirmed (50,819 cycles, 10,214 users), % (95% CI) | 4.3 (4.1-4.5) | | |
| **Users reporting ovulation-suppressing contraception**[b] | | | |
| Cycles confirmed (25,331 cycles, 3184 users), % (95% CI) | 23.9 (22.8-24.9) | | |
| **Manual charting**[c] | | | |
| | Set 1[d] | Set 2[e] | Both sets |
| Cycles charted | 100 | 93 | 193 |
| Charted as ovulatory | 56 | 51 | 107 |
| Charted as not ovulatory | 11 | 8 | 19 |
| Could not be classified | 33 | 34 | 67 |
| Confirmed, of cycles charted as ovulatory | 47/56 | 46/51 | 93/107 |
| Not confirmed, of cycles charted as not ovulatory | 11/11 | 7/8 | 18/19 |
| Confirmed, of cycles that could not be classified | 21/33 | 20/34 | 41/67 |
| OvuSense ovulation day within 1 day of the charted ovulation day | 27/47 | 28/46 | 55/93 |
| OvuSense ovulation day within 2 days of the charted ovulation day | 36/47 | 37/46 | 73/93 |
| LH[f]-based ovulation day within 1 day of the charted ovulation day, same cycles | 27/47 | 30/46 | 57/93 |
| LH-based ovulation day within 2 days of the charted ovulation day, same cycles | 35/47 | 39/46 | 74/93 |
| Charted ovulation day nearer the OvuSense ovulation day | 17/47 | 11/46 | 28/93 |
| Charted ovulation day nearer the LH-based ovulation day | 16/47 | 16/46 | 32/93 |
| Cycles with the OvuSense and LH-based ovulation days more than 3 days apart | | | |
| Charted ovulation day within 1 day of the OvuSense ovulation day | 2/5 | 2/8 | 4/13 |
| Charted ovulation day within 1 day of the LH-based ovulation day | 2/5 | 2/8 | 4/13 |
| **Urine hormone study, 19 cycles** | | | |
| Cycles with a PdG[g]-supported ovulation day | 13/19 | | |
| Confirmed | 10/13 | | |
| OvuSense ovulation day within 1 day of the PdG-supported ovulation day | 7/10 | | |
| OvuSense ovulation day within 2 days of the PdG-supported ovulation day | 10/10 | | |
| Cycles without a PdG-supported ovulation day: confirmed | 4/6 | | |

[a] Cycles rebuilt without any sustained temperature rise, so a confirmation in them counts as false.

[b] Every completed cycle, at any wear, of users who reported a contraceptive method that suppresses ovulation (combined pill, vaginal ring, implant, injection, or patch), after the exclusions for age and for users not recorded as female. These users were excluded from all other analyses. The method was the user's latest setup answer, and adherence was not recorded, so this share is not a false-confirmation rate.

[c] The cycles were chosen to over-represent disagreement between the algorithm and the luteinizing hormone-based ovulation day, so the counts do not estimate accuracy.

[d] Cycles with a positive test logged after negative tests.

[e] Cycles with positive tests on 2 or more days, without the 7 cycles that were also in set 1.

[f] LH: luteinizing hormone.

[g] PdG: pregnanediol glucuronide.

Table S7: Forecasts of the next menstruation at confirmation, in cycles with an ovulation day returned before menstruation. Values are the percentages of forecasts within 1, 2, and 3 days of the next logged start of menstruation, with 95% confidence intervals in parentheses, from a bootstrap that resampled users. Differences are in percentage points. Table S1 defines the forecasts. LH, luteinizing hormone; MAE, mean absolute error.

| Forecast | Within 1 day | Within 2 days | Within 3 days | MAE, days |
| --- | --- | --- | --- | --- |
| **LH-tested cycles with a day returned before menstruation (3482 cycles, 2049 users)** | | | | |
| Calendar forecast | 39.4 (37.6 to 41.2) | 59.3 (57.5 to 61.1) | 71.8 (70.1 to 73.6) | 3.52 |
| Luteal-based forecast | 45.9 (44.1 to 47.5) | 65.9 (64.2 to 67.6) | 77.7 (76.2 to 79.2) | 3.15 |
| Combined forecast | 49.3 (47.6 to 51.0) | 71.1 (69.4 to 72.7) | 82.1 (80.6 to 83.5) | 2.86 |
| Model-combined forecast | 50.9 (49.1 to 52.6) | 72.0 (70.3 to 73.6) | 83.4 (82.0 to 84.8) | 2.79 |
| Luteal-based minus calendar, points | 6.5 (4.3 to 8.7) | 6.6 (4.5 to 8.9) | 5.9 (4.0 to 7.9) | |
| Combined minus calendar, points | 9.9 (8.1 to 11.7) | 11.8 (10.3 to 13.4) | 10.3 (8.9 to 11.7) | |
| Combined minus luteal-based, points | 3.4 (1.5 to 5.3) | 5.2 (3.4 to 6.9) | 4.4 (2.9 to 5.7) | |
| Model-combined minus combined, points | 1.6 (0.5 to 2.7) | 0.9 (−0.0 to 1.8) | 1.3 (0.6 to 2.0) | |
| Model-combined minus calendar, points | 11.5 (9.6 to 13.4) | 12.7 (11.0 to 14.4) | 11.6 (10.1 to 13.0) | |
| Day-1 model forecast alone | 43.5 (41.7 to 45.2) | 62.5 (60.8 to 64.3) | 75.6 (74.0 to 77.2) | 3.29 |
| **LH-tested cycles still confirmed at cycle close (3362 cycles, 1999 users)** | | | | |
| Calendar forecast | 39.7 (37.9 to 41.5) | 59.8 (57.9 to 61.8) | 72.4 (70.7 to 74.2) | 3.32 |
| Luteal-based forecast | 46.7 (45.0 to 48.5) | 66.8 (65.1 to 68.6) | 78.4 (77.0 to 80.0) | 2.93 |
| Combined forecast | 49.9 (48.1 to 51.7) | 71.7 (70.0 to 73.4) | 82.7 (81.3 to 84.1) | 2.65 |
| Model-combined forecast | 51.5 (49.8 to 53.2) | 72.7 (71.1 to 74.4) | 84.1 (82.7 to 85.4) | 2.58 |
| Luteal-based minus calendar, points | 7.0 (4.6 to 9.3) | 7.0 (4.6 to 9.4) | 6.0 (4.0 to 8.0) | |
| Combined minus calendar, points | 10.1 (8.4 to 12.0) | 11.9 (10.2 to 13.5) | 10.3 (8.8 to 11.7) | |
| Combined minus luteal-based, points | 3.2 (1.1 to 5.2) | 4.9 (3.1 to 6.6) | 4.3 (2.8 to 5.7) | |
| Model-combined minus combined, points | 1.6 (0.5 to 2.7) | 1.0 (0.0 to 2.0) | 1.4 (0.7 to 2.1) | |
| Model-combined minus calendar, points | 11.7 (9.8 to 13.7) | 12.9 (11.0 to 14.6) | 11.6 (10.1 to 13.2) | |
| Day-1 model forecast alone | 43.9 (42.1 to 45.8) | 63.1 (61.4 to 64.9) | 76.2 (74.7 to 77.7) | 3.08 |
| **General cohort, cycles with a day returned before menstruation (43,843 cycles, 9716 users)** | | | | |
| Calendar forecast | 43.7 (43.2 to 44.3) | 63.8 (63.2 to 64.4) | 76.1 (75.6 to 76.7) | 2.97 |
| Luteal-based forecast | 49.5 (48.9 to 50.1) | 70.2 (69.7 to 70.8) | 81.6 (81.1 to 82.0) | 2.62 |
| Combined forecast | 52.9 (52.3 to 53.4) | 73.8 (73.2 to 74.3) | 85.0 (84.5 to 85.4) | 2.40 |
| Model-combined forecast | 54.8 (54.2 to 55.3) | 75.5 (75.0 to 76.0) | 86.3 (85.9 to 86.7) | 2.32 |
| Luteal-based minus calendar, points | 5.8 (5.0 to 6.5) | 6.5 (5.8 to 7.1) | 5.4 (4.8 to 6.0) | |
| Combined minus calendar, points | 9.2 (8.6 to 9.7) | 10.0 (9.5 to 10.4) | 8.8 (8.4 to 9.2) | |
| Combined minus luteal-based, points | 3.4 (2.8 to 4.0) | 3.5 (3.0 to 4.0) | 3.4 (3.0 to 3.8) | |
| Model-combined minus combined, points | 1.9 (1.6 to 2.2) | 1.8 (1.5 to 2.0) | 1.3 (1.1 to 1.5) | |
| Model-combined minus calendar, points | 11.0 (10.5 to 11.6) | 11.8 (11.2 to 12.2) | 10.1 (9.7 to 10.6) | |
| Day-1 model forecast alone | 46.7 (46.2 to 47.3) | 67.0 (66.4 to 67.5) | 79.1 (78.6 to 79.7) | 2.77 |

Table S8: Forecasts of the next menstruation within 2 days, by days before menstruation, in all eligible LH-tested cycles and in the general cohort. Until a cycle is confirmed, the combined forecast is the calendar forecast and the model-combined forecast is the day-1 model forecast. Values are percentages with 95% confidence intervals. One general-cohort cycle had no day-1 model forecast and is left out. LH, luteinizing hormone.

| Days before the next menstruation | Cycles, n | Calendar, % (95% CI) | Combined, % (95% CI) | Model-combined, % (95% CI) |
|---|---:|---|---|---|
| **LH-tested cycles** | | | | |
| 21 | 4382 | 58.1 (56.3-59.7) | 58.0 (56.2-59.6) | 61.7 (60.0-63.2) |
| 18 | 4402 | 57.8 (56.1-59.4) | 57.7 (56.0-59.3) | 61.3 (59.6-62.8) |
| 14 | 4407 | 57.8 (56.0-59.4) | 57.4 (55.7-59.0) | 60.7 (59.1-62.3) |
| 12 | 4407 | 57.8 (56.0-59.4) | 58.2 (56.5-59.8) | 61.4 (59.8-63.0) |
| 11 | 4407 | 57.8 (56.0-59.4) | 59.6 (58.0-61.2) | 62.8 (61.2-64.4) |
| 10 | 4407 | 57.8 (56.0-59.4) | 61.4 (59.8-63.1) | 64.5 (62.9-66.1) |
| 8 | 4407 | 57.8 (56.0-59.4) | 65.1 (63.5-66.7) | 67.9 (66.3-69.4) |
| 7 | 4407 | 57.8 (56.0-59.4) | 66.4 (64.9-68.0) | 68.8 (67.3-70.4) |
| 6 | 4407 | 57.8 (56.0-59.4) | 67.1 (65.5-68.6) | 69.4 (67.9-70.9) |
| 5 | 4407 | 57.8 (56.0-59.4) | 67.4 (65.8-68.9) | 69.5 (68.0-71.0) |
| 4 | 4407 | 57.8 (56.0-59.4) | 67.6 (66.0-69.2) | 69.5 (68.0-71.0) |
| **General cohort** | | | | |
| 21 | 50,232 | 62.2 (61.6-62.8) | 62.1 (61.5-62.7) | 65.3 (64.7-65.8) |
| 18 | 50,772 | 61.6 (61.0-62.2) | 61.4 (60.8-62.0) | 64.5 (63.9-65.1) |
| 14 | 51,158 | 61.1 (60.5-61.8) | 60.6 (60.0-61.2) | 63.5 (63.0-64.1) |
| 12 | 51,158 | 61.1 (60.5-61.8) | 61.2 (60.6-61.8) | 63.8 (63.3-64.4) |
| 11 | 51,158 | 61.1 (60.5-61.8) | 62.5 (61.9-63.1) | 65.0 (64.4-65.6) |
| 10 | 51,158 | 61.1 (60.5-61.8) | 64.6 (64.0-65.2) | 66.9 (66.4-67.5) |
| 8 | 51,158 | 61.1 (60.5-61.8) | 69.3 (68.7-69.9) | 71.2 (70.7-71.8) |
| 7 | 51,158 | 61.1 (60.5-61.8) | 70.4 (69.9-71.0) | 72.4 (71.8-72.9) |
| 6 | 51,158 | 61.1 (60.5-61.8) | 70.9 (70.3-71.5) | 72.8 (72.3-73.4) |
| 5 | 51,158 | 61.1 (60.5-61.8) | 71.0 (70.5-71.6) | 72.9 (72.4-73.4) |
| 4 | 51,158 | 61.1 (60.5-61.8) | 70.8 (70.3-71.4) | 72.6 (72.1-73.2) |

Table S9: Forecasts of the next menstruation within 2 days at confirmation, by group. Values are percentages with 95% confidence intervals in parentheses, and the last column is a difference in percentage points. LH, luteinizing hormone; PMOS, polyendocrine metabolic ovarian syndrome.

| Group | Cycles, n | Calendar | Luteal-based | Combined | Model-combined | Combined minus luteal-based, points |
| --- | ---: | --- | --- | --- | --- | --- |
| **LH-tested cycles** | | | | | | |
| All cycles | 3482 | 59.3 (57.5 to 61.1) | 65.9 (64.2 to 67.6) | 71.1 (69.4 to 72.7) | 72.0 (70.3 to 73.6) | 5.2 (3.4 to 6.9) |
| Regular wear | 2156 | 59.4 (57.1 to 61.7) | 67.8 (65.8 to 69.9) | 71.9 (70.0 to 74.0) | 72.7 (70.8 to 74.8) | 4.1 (2.1 to 6.2) |
| Reported regular cycles | 2688 | 65.8 (63.9 to 67.8) | 68.8 (66.8 to 70.5) | 76.5 (74.8 to 78.3) | 77.5 (75.8 to 79.1) | 7.7 (5.9 to 9.6) |
| Reported irregular cycles | 794 | 37.2 (33.3 to 40.9) | 56.3 (52.4 to 60.0) | 52.8 (49.0 to 56.1) | 53.4 (49.6 to 57.1) | −3.5 (−7.4 to 0.5) |
| No PMOS reported | 2850 | 62.7 (60.7 to 64.6) | 67.8 (66.0 to 69.6) | 74.1 (72.3 to 75.9) | 74.9 (73.2 to 76.6) | 6.3 (4.5 to 8.1) |
| PMOS reported | 632 | 43.8 (39.8 to 47.9) | 57.3 (53.0 to 61.6) | 57.3 (53.2 to 61.1) | 58.9 (54.4 to 63.1) | 0.0 (−4.6 to 4.4) |
| **General cohort** | | | | | | |
| All cycles | 43,843 | 63.8 (63.2 to 64.4) | 70.2 (69.7 to 70.8) | 73.8 (73.2 to 74.3) | 75.5 (75.0 to 76.0) | 3.5 (3.0 to 4.0) |
| Reported regular cycles | 36,773 | 67.6 (67.0 to 68.3) | 71.9 (71.3 to 72.5) | 76.8 (76.2 to 77.3) | 78.6 (78.1 to 79.1) | 4.9 (4.3 to 5.4) |
| Reported irregular cycles | 7070 | 43.8 (42.2 to 45.3) | 61.6 (60.0 to 63.0) | 58.1 (56.6 to 59.5) | 59.7 (58.3 to 61.2) | −3.5 (−4.9 to −2.1) |
| No PMOS reported | 39,138 | 65.0 (64.4 to 65.7) | 70.9 (70.3 to 71.4) | 74.7 (74.2 to 75.3) | 76.5 (76.0 to 77.1) | 3.9 (3.4 to 4.4) |
| PMOS reported | 4705 | 53.3 (51.2 to 55.4) | 65.0 (63.1 to 66.8) | 65.7 (63.8 to 67.4) | 67.2 (65.3 to 69.1) | 0.6 (−1.1 to 2.3) |
