## Additional file 2 for "Ovulation confirmation and menstruation forecasting from smart ring temperature: a validation study"

STARD 2015 checklist for: Ovulation confirmation and menstruation forecasting from smart ring temperature: a validation study

The items are those of the Standards for Reporting of Diagnostic Accuracy Studies (STARD) 2015 statement (Bossuyt PM, Reitsma JB, Bruns DE, et al. BMJ. 2015;351:h5527). The index test is the OvuSense algorithm run on ring temperature, the reference standard is the day after the last positive urinary luteinizing hormone (LH) test, and the target condition is ovulation. The last column names the section of the article that reports each item.

| No | Item | Reported in |
| --- | --- | --- |
| **Title or abstract** | | |
| 1 | Identification as a study of diagnostic accuracy using at least one measure of accuracy (such as sensitivity, specificity, predictive values, or AUC) | Abstract, Results (sensitivity and positive predictive value) |
| **Abstract** | | |
| 2 | Structured summary of study design, methods, results, and conclusions | Abstract |
| **Introduction** | | |
| 3 | Scientific and clinical background, including the intended use and clinical role of the index test | Background; Background, Prior work |
| 4 | Study objectives and hypotheses | Background, Objectives |
| **Methods** | | |
| *Study design* | | |
| 5 | Whether data collection was planned before the index test and reference standard were performed (prospective study) or after (retrospective study) | Methods, Study design; Declarations, Ethics approval and consent to participate |
| *Participants* | | |
| 6 | Eligibility criteria | Methods, Participants and data |
| 7 | On what basis potentially eligible participants were identified (such as symptoms, results from previous tests, inclusion in registry) | Methods, Participants and data (users who had logged a positive urinary LH test) |
| 8 | Where and when potentially eligible participants were identified (setting, location and dates) | Methods, Participants and data |
| 9 | Whether participants formed a consecutive, random or convenience series | Methods, Participants and data (every eligible LH-tested cycle; the general cohort from a random sample of users) |
| *Test methods* | | |
| 10a | Index test, in sufficient detail to allow replication | Methods, Temperature sensor; Methods, Algorithm; Additional file 1, Supplementary Methods S1 |
| 10b | Reference standard, in sufficient detail to allow replication | Methods, Reference standard |
| 11 | Rationale for choosing the reference standard (if alternatives exist) | Background, Objectives; Methods, Reference standard; Discussion, Strengths and limitations |
| 12a | Definition of and rationale for test positivity cut-offs or result categories of the index test, distinguishing pre-specified from exploratory | Methods, Algorithm |

| No | Item | Reported in |
| --- | --- | --- |
| 12b | Definition of and rationale for test positivity cut-offs or result categories of the reference standard, distinguishing pre-specified from exploratory | Methods, Reference standard; Methods, Outcomes |
| 13a | Whether clinical information and reference standard results were available to the performers or readers of the index test | Methods, Algorithm (the algorithm receives nightly temperature values only) |
| 13b | Whether clinical information and index test results were available to the assessors of the reference standard | Methods, Reference standard (users performed and logged the tests); Methods, Checks that include negative cycles (blinded manual charting) |
| *Analysis* | | |
| 14 | Methods for estimating or comparing measures of diagnostic accuracy | Methods, Outcomes; Methods, Statistical analysis |
| 15 | How indeterminate index test or reference standard results were handled | Methods, Outcomes (unconfirmed cycles); Methods, Checks that include negative cycles (charts that could not be classified) |
| 16 | How missing data on the index test and reference standard were handled | Methods, Participants and data (regular wear); Methods, Outcomes (cycles with any amount of wear) |
| 17 | Any analyses of variability in diagnostic accuracy, distinguishing pre-specified from exploratory | Methods, Outcomes (additional analyses; descriptive results by group) |
| 18 | Intended sample size and how it was determined | Methods, Participants and data (every eligible cycle was included) |
| **Results** | | |
| *Participants* | | |
| 19 | Flow of participants, using a diagram | Results, Cohorts; Additional file 1, Figure S1 |
| 20 | Baseline demographic and clinical characteristics of participants | Table 1 |
| 21a | Distribution of severity of disease in those with the target condition | Not applicable. The target condition is ovulation. Table 1 gives cycle regularity and reported conditions. |
| 21b | Distribution of alternative diagnoses in those without the target condition | Not applicable |
| 22 | Time interval and any clinical interventions between index test and reference standard | Methods, Algorithm; Methods, Reference standard; Results, Confirmation of ovulation and its timing |
| *Test results* | | |
| 23 | Cross tabulation of the index test results (or their distribution) by the results of the reference standard | Results, Sensitivity and positive predictive value; Figure 2A; Additional file 1, Table S3 |
| 24 | Estimates of diagnostic accuracy and their precision (such as 95% confidence intervals) | Results, Sensitivity and positive predictive value; Figure 3; Additional file 1, Tables S3 and S5 |
| 25 | Any adverse events from performing the index test or the reference standard | Not applicable. The study analyzed records that users had already logged. |
| **Discussion** | | |
| 26 | Study limitations, including sources of potential bias, statistical uncertainty, and generalisability | Discussion, Strengths and limitations; Discussion, Checks that include negative cycles |

| No | Item | Reported in |
| --- | --- | --- |
| 27 | Implications for practice, including the intended use and clinical role of the index test | Discussion, Forecasting menstruation from the OvuSense ovulation day; Conclusions |
| **Other information** | | |
| 28 | Registration number and name of registry | Not registered |
| 29 | Where the full study protocol can be accessed | Not publicly available. The ethics committee approved the protocol (Declarations, Ethics approval and consent to participate). |
| 30 | Sources of funding and other support; role of funders | Declarations, Funding; Declarations, Competing interests |
